# Bulk *ACTA2* is a compartment-mixed readout whose validity depends on fibrosis stage

**DOI:** 10.64898/2026.12.14.26370473

**Authors:** Meng Wang, Mingchen Zhang, Ruiting Shen, Yueqiu Wang, Yande Zhou, Yiqiong Sun

## Abstract

**Background:** *ACTA2* (α-smooth muscle actin) is the most widely used marker of fibroblast activation in fibrosis trials, but it is also expressed by mural cells; the consequence for its performance as a readout has not been quantified.

**Methods:** We compared *ACTA2* with pre-specified *COL1A1*, 11 matrix genes and mural markers in secondary analyses of ten public cohorts across four organs (n = 60–313), using liver F2+ versus F0–F1 contrasts and meta-analysis; compartment of origin came from single-cell transcriptomes and gene-level loading.

**Findings:** Pre-specified *COL1A1* outperformed *ACTA2* in every cohort measured (pooled ΔAUC 0.164 [ΔAUC = difference in area under the curve], 95% CI 0.134–0.193; I² = 0%). *ACTA2*—reported as a quantitative endpoint in 45.7% of the literature—performed near chance at stage F2 alone (AUC 0.355, below the null) and, at the F2+ contrast, missed 83–84% of affected patients at 90% specificity while implying trial sample sizes up to 390,000 per arm; across seven staged cohorts the F2 AUC pooled to 0.487 (0.425–0.550), and the marker became top-ranking only at F4 (0.877). The signal is mural-weighted: mural cells were a median 3.2% of CD45-negative cells yet carried 88.6% of *ACTA2* transcripts.

**Interpretation:** Bulk *ACTA2* is a mural-weighted, compartment-mixed readout whose validity depends on stage; it should not be a stand-alone early-fibrosis marker or pharmacodynamic endpoint, and compartment-matched matrix markers are preferable.

**Funding:** National Natural Science Foundation of China (No. 72274189); Project of Leading Clinical Discipline of Zhejiang Province; Project of Ningbo Leading Medical & Health Discipline (2026-A-23).

**Research in context:** *Evidence before this study:* We searched PubMed and the Gene Expression Omnibus up to 28 November 2026 for human studies of fibrosis markers. For thirty years, α-smooth muscle actin (*ACTA2*) has been the standard marker of scar-forming cells and is widely used to test whether new antifibrotic drugs work. It has long been known that blood-vessel smooth-muscle cells also make this protein, even in healthy organs. We found no study that quantified how much of the *ACTA2* signal in a biopsy comes from scar-forming cells rather than vessels, or what this means for detecting early fibrosis.

*Added value of this study:* We measured this directly using public data from ten independent studies of four organs (1,452 samples), plus single-cell, spatial and animal data. In early liver fibrosis, *ACTA2* performed no better than an average gene and missed about four in five affected patients; only in advanced disease did it become a top-ranking marker. A collagen gene (*COL1A1*), a direct product of scar-forming cells, outperformed *ACTA2* in every study, because vessels — which do not change as scarring develops — carry most of the *ACTA2* signal.

*Implications of all the available evidence:* Measuring early fibrosis with *ACTA2* alone is likely to hide a real treatment effect, since most of its signal comes from vessels rather than from the scar process itself. For early-stage trials, a marker tied to the scar compartment, such as a collagen, is preferable. This changes how fibrosis studies should choose their measurement tools; it does not change how patients are diagnosed or treated today.

## 1. Introduction

Fibrosis—the excessive deposition of extracellular matrix—underlies organ failure in the liver, lung, kidney and heart, and contributes to a substantial fraction of global mortality.^1–10^ Because fibrosis is more tractable before architectural remodelling becomes irreversible, considerable effort has gone into identifying tissue and circulating markers that detect it early.^11–16^ In clinical practice, fibrosis is assessed with validated histological scores^17^ and with imaging and non-invasive tests,^18–21^ using current consensus nomenclature^22,23^; *ACTA2* is not a diagnostic test.

In research and drug development, however, α-smooth muscle actin (α-SMA, encoded by *ACTA2*) occupies a singular position. It has been used for three decades as the defining marker of activated fibroblasts and hepatic stellate cells, and it is the default readout in bulk transcriptomic studies of fibrosis. Its appeal is mechanistic: α-SMA is a component of the contractile apparatus that activated myofibroblasts assemble, and its expression is induced by TGF-β1 and mechanical stiffness in vitro.^24,25^ The same properties have made *ACTA2* a common pharmacodynamic endpoint in antifibrotic trials and a default marker in mechanistic studies.

Three observations complicate its use as a readout of fibrosis itself. First, *ACTA2* is constitutively expressed by vascular smooth muscle cells and pericytes,^26,27^ so a variable fraction of the bulk signal originates outside the fibrotic compartment; a single-cell integration across the same four organs found *ACTA2* highest in pericytes and vascular smooth muscle cells, negatively correlated with an extracellular-matrix score, and concluded that *ACTA2* is not a precise marker of ECM-producing cells.^28^ Second, myofibroblasts are heterogeneous: *ACTA2* is an inconsistent marker of collagen-producing fibroblasts across organ-fibrosis models,^29^ and single-cell studies have identified fibroblast states that deposit collagen with comparatively little *ACTA2* expression.^30–33^ Third, the balance between these sources may change with disease stage, because myofibroblast expansion is modest in early fibrosis and substantial in established disease.

These observations are individually well established. What has not been quantified is their consequence for *ACTA2* as a bulk readout: whether the marker performs acceptably in early fibrosis, the stage at which detection would change management, and whether its performance depends systematically on stage, organ or sampling compartment. This is a question about readout validity, not about replacing clinical diagnostic pathways.

The possibility that bulk transcriptomic differences largely reflect cellular composition has recently been raised outside fibrosis. In ovarian, gastric and melanoma tumours, bulk expression subtypes and differential-expression axes were reproduced by tissue composition alone.^34–36^ In fibrotic disease, cross-organ single-cell atlases have shown that cell-type composition varies widely between organs and studies and that some datasets experimentally enriched for particular cell types,^37^ and that bulk and single-nucleus estimates of composition change agree only modestly.^38^ Discordance between *ACTA2* RNA and αSMA protein within fibroblast populations has also been reported.^39^ What has not been tested is whether these general concerns change the measured performance of a specific fibrosis readout, which is the question we address here.

We therefore performed a stage-resolved comparison of *ACTA2* with matrix and mural markers across ten independent bulk cohorts spanning four organs and five diseases. Liver analyses used the F2+ (F2–F4 versus F0–F1) endpoint. Each marker was benchmarked against all genes in the same cohort, single-cell transcriptomes and compartment marker scores were used to assign each marker to its cellular source, and matrix markers were compared with contractile and mural markers assayed in the same cohorts. We report that bulk *ACTA2* is a compartment-mixed signal that performs near chance in early F2+ fibrosis and becomes a top-ranked marker only once fibrosis is advanced, and we provide a two-compartment explanation for this pattern. The design of the study is summarised in Figure 1.

**Figure 1.**
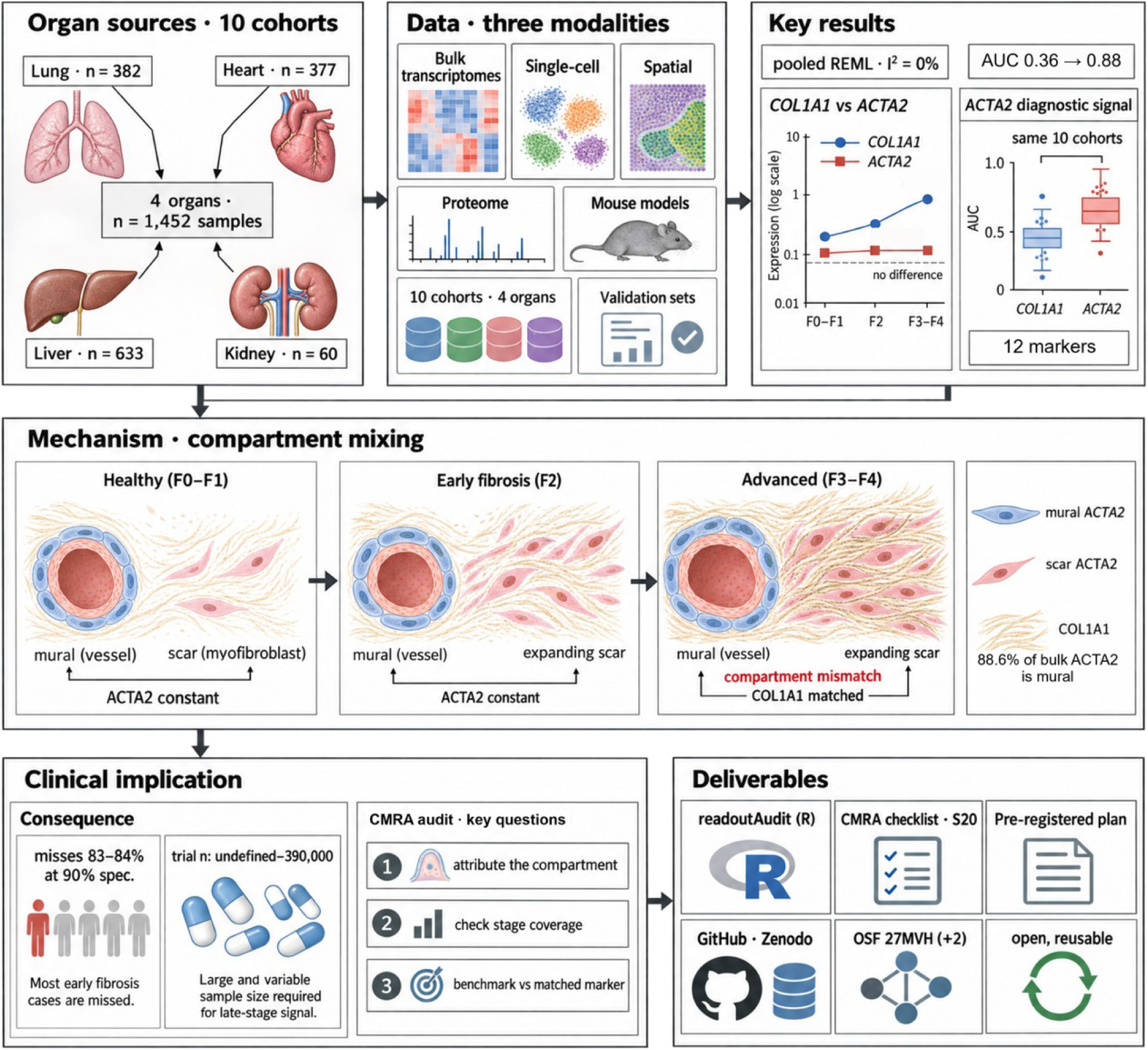
Study overview. Ten public bulk transcriptomic cohorts from four organ systems (liver, lung, kidney, heart; n = 1,452 samples) were analysed under a pre-specified plan (OSF) with three data modalities: bulk transcriptomes, single-cell and spatial maps (CosMx, Visium, MERFISH), and orthogonal evidence (proteome, mouse models). The pre-specified benchmark (*COL1A1* versus *ACTA2*) gave a pooled ΔAUC of 0.164 (95% CI 0.134–0.193; k = 10; I² = 0%), and stage-resolved discrimination was 0.36 at F2 and 0.88 at F4. The mechanism panel shows why: a constant mural-cell baseline (88.6% of bulk *ACTA2*) dilutes the inducible scar signal, so at 90% specificity *ACTA2* missed 83–84% of F2+ patients and the implied trial size reached 390,000 per arm (*COL1A1*: 160–200). The deliverables are the pre-registered plan, the compartment-matched readout audit (Table S20) and the readoutAudit R package (GitHub, Zenodo); the audit panel illustrates three key questions of the five-question checklist. The anatomical illustration was generated with the AI tool KIMEO (科秒) and subsequently edited; all data, labels and layout were produced by the authors.

## 2. Methods

### 2.1 Cohort selection

We assembled ten publicly available human bulk transcriptomic cohorts that met four criteria: a fibrosis-related phenotype with an explicit control or low-fibrosis comparator; at least 50 samples; a processed expression matrix available without restriction; and annotation sufficient to assign stage or disease group. Cohorts spanned liver (five), lung (two), kidney (one) and heart (two), and covered metabolic dysfunction-associated steatotic liver disease (MASLD), hepatitis B virus (HBV) infection, idiopathic pulmonary fibrosis (IPF), chronic kidney disease (CKD) and dilated or ischaemic cardiomyopathy (Table 1). These cohorts have been described previously.^40–43^ GSE162694 was analysed with DESeq2^44^ size factors (median-of-ratios) and log2(normalized counts + 1), GSE130970 as log2(TPM + 1), and GSE135251 as log2(DESeq2-normalized counts + 1); the platform column in Table 1 states these scales. The identification and disposition of every cohort used anywhere in this study is shown in Figure S8. On submission we re-ran the identification protocol: a GEO database search returned 3,152 records (liver 903, lung 650, kidney 975, heart 624) and snowballing from review reference lists and GEO cohort records contributed 20 further records (3,172 in total). Title-level screening of the 3,152 search-arm records excluded 2,896: 1,547 were not bulk tissue transcriptomes, 1,023 had fewer than 50 samples, 115 carried no fibrosis contrast and 211 were duplicate or otherwise non-eligible, leaving 256 search-arm records, which together with the 20 snowballed records gave 276 assessed records; the ten discovery cohorts of Table 1 all originate from the snowballed set and meet the criteria of this section.

**Table 1.**
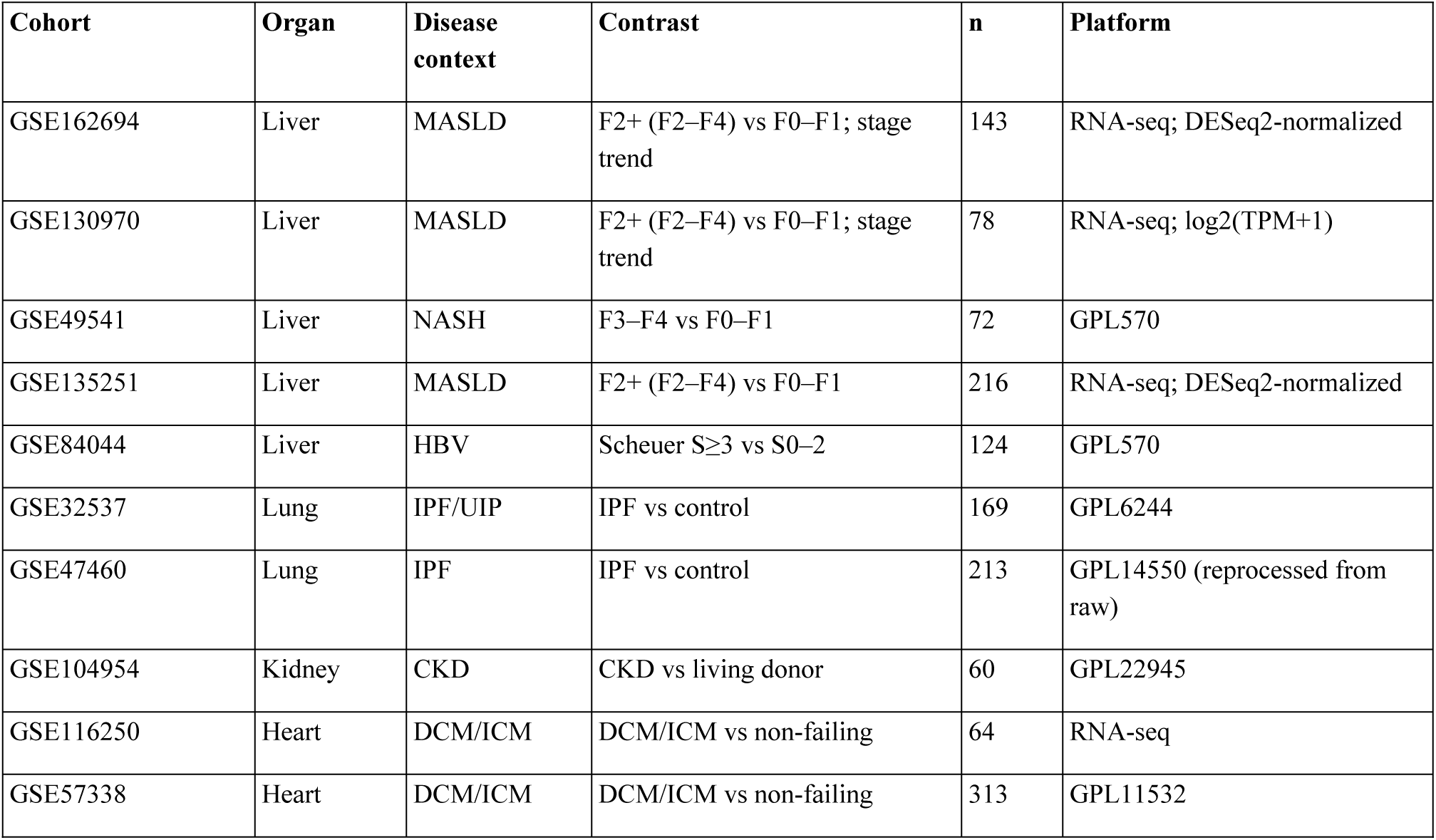
Cohorts included in the analysis.

| **Cohort** | **Organ** | **Disease context** | **Contrast** | **n** | **Platform** |
|---|---|---|---|---|---|
| GSE162694 | Liver | MASLD | F2+ (F2–F4) vs F0–F1; stage trend | 143 | RNA-seq; DESeq2-normalized |
| GSE130970 | Liver | MASLD | F2+ (F2–F4) vs F0–F1; stage trend | 78 | RNA-seq; log2(TPM+1) |
| GSE49541 | Liver | NASH | F3–F4 vs F0–F1 | 72 | GPL570 |
| GSE135251 | Liver | MASLD | F2+ (F2–F4) vs F0–F1 | 216 | RNA-seq; DESeq2-normalized |
| GSE84044 | Liver | HBV | Scheuer S≥3 vs S0–2 | 124 | GPL570 |
| GSE32537 | Lung | IPF/UIP | IPF vs control | 169 | GPL6244 |
| GSE47460 | Lung | IPF | IPF vs control | 213 | GPL14550 (reprocessed from raw) |
| GSE104954 | Kidney | CKD | CKD vs living donor | 60 | GPL22945 |
| GSE116250 | Heart | DCM/ICM | DCM/ICM vs non-failing | 64 | RNA-seq |
| GSE57338 | Heart | DCM/ICM | DCM/ICM vs non-failing | 313 | GPL11532 |

### 2.2 Marker selection

Markers were chosen a priori and grouped by function. The contractile set comprised *ACTA2*, *MYH11*, *CNN1*, *TAGLN*, *MYOCD*, SRF, LMOD1 and *ACTG2*. The matrix set comprised *COL1A1*, *COL1A2*, *COL3A1*, *COL5A1*, *LUM*, *DCN*, *FN1*, *POSTN*, *TIMP1*, FBLN1, LOX and *SPARC*; BGN, ASPN and FNDC1 are absent from at least two platforms and are not meta-analysed. All analyses were conducted on the expression scale supplied by each cohort; for ranking, genes were used as provided and no post hoc selection of markers was permitted.

### 2.3 Discrimination analysis

For each cohort and marker we computed the area under the receiver operating characteristic curve (AUC) for the disease or fibrosis contrast defined in Table 1, using pROC^45^; microarray and RNA-seq matrices were used on their deposited scales, with limma^46^ for probe-level summarisation. AUCs were compared with the DeLong test for correlated curves,^47^ and 95% confidence intervals were obtained by the DeLong method.

ΔAUC was defined as matrix marker minus *ACTA2* throughout (positive = matrix marker better). Paired bootstrap resampling (2,000 replicates, stratified by outcome) provided 95% confidence intervals for ΔAUC. Cohort-specific estimates were combined by REML random-effects meta-analysis; we report I² and 95% prediction intervals, and a DeLong analytic standard error as a sensitivity analysis. To translate discrimination into clinically interpretable terms we computed sensitivity at 90% specificity, the corresponding miss rate, and positive and negative predictive values at a 20% prevalence typical of an enriched referral population.

### 2.4 Genome-wide ranking

AUC was computed for every gene in each cohort and converted to a within-cohort percentile. Because the null width depends on group sizes, we also computed z = (AUC − 0.5) / SD_null, SD_null = √((n1 + n2 + 1) / (12 n1 n2)); percentiles were compared only within cohort (median genome-wide AUC 0.428–0.532), and z-scores are within-cohort summaries only. Ranking was performed in the six cohorts in which the top-ranked genes were biologically interpretable; in the kidney cohort, top-ranked genes were dominated by nuclear transcription and replication factors and pseudobulk estimates were directionally discordant with bulk, so genome-wide ranking was not interpreted for that cohort.

### 2.5 Stage-resolved analysis

In the two MASLD cohorts with F0–F4 staging (GSE162694 and GSE130970), marker levels were summarised by stage, correlated with stage by Spearman’s rho, and evaluated by AUC for F2+ and F3+ contrasts. Fold induction at F2+ was computed on the linear scale relative to F0–F1.

### 2.6 Single-cell analysis

We used four public single-cell datasets: human liver GSE136103 (58,358 cells),^31^ full-liver GSE115469 (8,444 cells),^48^ human lung GSE135893 (29 samples)^32^ and human kidney GSE183276 (109,741 cells),^33,49^ together with published liver, lung and kidney atlases.^50–53^ For each cluster we computed marker detection and mean log-normalised expression (Table S4), with cluster calls generated in Seurat.^54^ Attribution used log2(TPM+1) converted per cell to 2^x−1; transcript share was the sum across a lineage divided by the sum across all cells, and per-cell concentration was the lineage mean. No pseudobulk or deconvolution was used for these estimates.

### 2.7 Deconvolution

Bulk deconvolution (NNLS, MuSiC^55^) was attempted but not used: the CD45-sorted GSE136103 reference failed the pre-specified plausibility gate, and a whole-tissue reference with an added mural signature left mural cells at ≤0.05% (Supplementary Note 1). We therefore used pre-specified marker scores: mural = *MYH11* + *CNN1* + *MYOCD* + *TAGLN* (*ACTA2* deliberately excluded); myofibroblast = *COL1A1* + *COL1A2* + *COL3A1* + *DCN* + *LUM*. Protein-level evidence used PXD027722, with HSC/myofibroblasts assigned by PDGFRA, *DES*, RELN and NGFR (none a target protein). Independent spatial analyses — single-cell CosMx of eleven staged sections (GSE312698; 57) and spot-level Visium of 33 staged biopsies (UQeSpace; 59) — showed *ACTA2* rising with stage through expansion of the *ACTA2*-positive compartment without per-cell upregulation, whereas *COL1A1* rose through both components; *ACTA2* discriminated late-stage but not early-stage Visium biopsies, where only a five-gene matrix score separated stages (exploratory; Supplementary Note 4).

### 2.8 Compartment-of-origin analysis

Mural and myofibroblast scores were mean gene-wise z-scores; the target gene was removed from both signatures before scoring. Scores were orthogonalised by residualisation (mural on myofibroblast and vice versa). For every gene with a finite F2+ AUC we computed partial correlations with the two residualised scores and defined the compartment-loading difference as r(myofibroblast) − r(mural). The primary test was the association between this difference and the within-cohort AUC percentile. Together with the discrimination, stage, decision-value and robustness analyses (Sections 2.3–2.5), these elements constitute a compartment-matched readout audit (CMRA), summarised as a checklist in Table S20.

### 2.9 Statistical analysis and analysis plan

AUCs were compared with the DeLong test; 95% CIs were obtained by DeLong. Paired bootstrap (2,000 replicates, stratified by outcome) gave ΔAUC CIs. Cohort estimates were combined by REML random-effects meta-analysis with I². Winner’s curse was max(AUC) − median(AUC) across the 12 matrix markers. Sample size used d = √2·Φ⁻¹(AUC), d_eff = effect·d, and n = 2(z_{1−α/2} + z_power)²/d_eff². Analysis plan archived; post hoc analyses labelled. Robustness to batch structure, principal-component adjustment, ribosomal and mitochondrial gene exclusion, sequencing depth and stage decomposition is summarised in Table S3.

### 2.11 Mouse generalization

Two public mouse resources were used to test cross-species generality. (i) The Dobie 2019 single-cell atlas of healthy and CCl4-injured mouse liver mesenchyme (GSE137720; 30,946 cells from five 10x samples) was used as deposited (16 clusters); clusters were annotated by marker means (mural: *Acta2*, *Myh11*, *Tagln*; fibroblasts: *Col1a1*, Dpt; hepatic stellate cells: Lrat), and each cluster’s share of total mesenchymal *Acta2* and *Col1a1* transcripts was computed from summed counts. (ii) The CCl4 bulk time series GSE222576 (Affymetrix MoGene-2.0-st; three control mice and three mice per timepoint at 2, 4, 6, 8 and 10 weeks) was analysed with trend statistics rather than per-timepoint AUCs, because the n = 3 resolution makes per-timepoint discrimination uninformative: per-gene Spearman correlation between expression and exposure duration across the 18 samples (with permutation P values), and fold changes versus the control mean at each timepoint. Marker panels were the mural set (*Myh11*, *Tagln*, *Cnn1*, *Pdgfrb*, *Rgs5*, *Myocd*) and the matrix set (*Col1a1*, *Col1a2*, *Col3a1*, *Dcn*, *Fn1*, *Timp1*, *Lum*).

### 2.12 Ethics statement

This study analysed only publicly available, de-identified human datasets (Table 1) and two public mouse datasets; no new human participants or animals were recruited or experimented on, so ethics approval and participant consent were not required. The reuse of each public resource is within its original consent and data-use terms.

## 3. Results

Bulk *ACTA2* was mural-weighted in the CD45-sorted GSE136103 reference: mural cells were a median 3.2% of CD45-negative cells (0.06–27.6% across samples) but carried 88.6% of *ACTA2* transcripts, whereas myofibroblasts were a median 0.3%. Within the same reference the mural fraction fell and the myofibroblast fraction rose in cirrhosis (median 0.8% versus 3.2% and 1.2% versus 0.3%; four versus six samples, three versus four donors), though neither was significant in a donor-level exact permutation test (35 labelings; P = 0.11 and 0.14). At bulk resolution deconvolution cannot resolve this compartment (≤0.05%; identifiability, not absence; Supplementary Note 1). The full-liver GSE115469 atlas did not capture mural cells, so it cannot estimate the share; per-cell *ACTA2* was 13.82 TPM in HSC/myofibroblasts versus 0.023–0.051 TPM in other lineages (270–600-fold), and the Human Protein Atlas reproduces it (nCPM 8,101 in stellate cells, 7,909 in smooth muscle, 2.9 in hepatocytes). A mural baseline that expands less than the matrix compartment dilutes the inducible myofibroblast signal, so bulk *ACTA2* should be flat in early fibrosis and rise only when myofibroblasts expand; the analyses below test this. Endothelial markers were inconsistent as a vascular-content proxy (median AUC 0.645 versus 0.471 in GSE162694 and GSE130970), so constancy is unconfirmed; the dilution argument requires only that the mural baseline expands less than the matrix signal.

### 3.1 Pre-specified *COL1A1*, not post-hoc best matrix, outperforms *ACTA2*

Across ten cohorts from four organs, pre-specified *COL1A1* achieved a higher AUC than *ACTA2* in every cohort (Table 2). ΔAUC ranged from 0.126 (lung IPF/UIP) to 0.254 (early MASLD) and was positive in all ten (DeLong P < 0.05 in nine; GSE116250 P = 0.053). GSE135251 (n = 216; 122 F2+ versus 94 F0–F1) reproduced the direction (0.743 versus 0.579; ΔAUC 0.164). The pooled random-effects estimate was 0.164 (95% CI 0.134–0.193; k = 10; I² = 0%; prediction interval excluded zero) (Figure 3; Table 3). In the GTEx postmortem reference (n = 226), *COL1A1* exceeded *ACTA2* at F2+ (0.670 versus 0.605) and F3–F4 (0.817 versus 0.636) (Table S12). A three-gene matrix score (mean z of *COL1A1*, *COL1A2* and *COL3A1*) exceeded *ACTA2* in all ten cohorts (AUC 0.64–0.93; pooled ΔAUC 0.154, 0.123–0.184; I² = 46%) and was stable to removing any cohort (0.145–0.174) (Table S11). *COL3A1* was measured in all ten and remained positive (0.152, 0.122–0.182; I² = 23%). GSE47460 *COL1A1* came from reprocessing the deposited raw data.

**Table 2.** Pre-specified *COL1A1* versus *ACTA2* in ten cohorts.

| **Cohort** | **n** | **COL1A1 AUC (95% CI)** | **ACTA2** | **ΔAUC (95% CI)** | **P** |
|---|---|---|---|---|---|
| Liver F2+ (GSE162694) | 143 | 0.760 (0.681–0.839) | 0.506 | 0.254 (0.132–0.372) | 5.7 × 10<sup>−5</sup> |
| Liver F2+ (GSE130970) | 78 | 0.651 (0.515–0.788) | 0.496 | 0.155 (0.004–0.306) | 0.043 |
| Liver advanced (GSE49541) | 72 | 0.892 (0.817–0.966) | 0.754 | 0.138 (0.010–0.276) | 0.043 |
| Liver F2+ (GSE135251) | 216 | 0.743 (0.677–0.810) | 0.579 | 0.164 (0.086–0.248) | 5.4 × 10<sup>−5</sup> |
| HBV S≥3 (GSE84044) | 124 | 0.820 (0.727–0.912) | 0.590 | 0.229 (0.132–0.333) | 1.2 × 10<sup>−5</sup> |
| Lung IPF/UIP (GSE32537) | 169 | 0.934 (0.894–0.974) | 0.809 | 0.126 (0.057–0.195) | 2.5 × 10<sup>−4</sup> |
| Lung IPF (GSE47460) | 213 | 0.933 (0.895–0.971) | 0.747 | 0.186 (0.113–0.258) | 7.0 × 10<sup>−7</sup> |
| Kidney CKD (GSE104954) | 60 | 0.751 (0.628–0.875) | 0.579 | 0.172 (0.029–0.323) | 0.030 |
| Heart DCM/ICM (GSE116250) | 64 | 0.787 (0.631–0.944) | 0.647 | 0.140 (0.013–0.289) | 0.053 |
| Heart DCM/ICM (GSE57338) | 313 | 0.669 (0.608–0.730) | 0.533 | 0.136 (0.059–0.210) | 2.7 × 10<sup>−4</sup> |

*ΔAUC = COL1A1 minus ACTA2 (positive = COL1A1 better); 95% CI is paired bootstrap. GSE47460 COL1A1 came from reprocessing the deposited raw data. P values are DeLong; intervals are paired bootstrap, so the two can disagree at the margin (GSE116250).*

**Table 3.** Random-effects meta-analysis of the twelve matrix markers versus *ACTA2*.

| **Marker** | **k** | **Pooled ΔAUC (95% CI)** | **95% PI** | **P** |
|---|---|---|---|---|
| COL1A1 | 10 | 0.164 (0.134–0.193) | 0.134–0.193 | 2.5 × 10<sup>−27</sup> |
| COL1A2 | 9 | 0.162 (0.132–0.192) | 0.132–0.192 | 1.3 × 10<sup>−25</sup> |
| COL3A1 | 10 | 0.152 (0.122–0.182) | 0.122–0.182 | 3.7 × 10<sup>−23</sup> |
| COL5A1 | 9 | 0.146 (0.111–0.181) | 0.111–0.181 | 3.2 × 10<sup>−16</sup> |
| LUM | 10 | 0.199 (0.167–0.230) | 0.167–0.230 | 8.2 × 10<sup>−36</sup> |
| DCN | 10 | 0.036 (−0.043–0.116) | −0.198–0.270 | 0.37 |
| FBLN1 | 9 | −0.008 (−0.070–0.053) | −0.171–0.155 | 0.79 |
| FN1 | 10 | −0.071 (−0.112–−0.029) | −0.134–−0.007 | 8.4 × 10<sup>−4</sup> |
| LOX | 9 | −0.078 (−0.182–0.026) | −0.384–0.227 | 0.14 |
| POSTN | 10 | −0.023 (−0.111–0.064) | −0.277–0.231 | 0.60 |
| SPARC | 9 | −0.009 (−0.046–0.027) | −0.046–0.027 | 0.61 |
| TIMP1 | 9 | 0.054 (−0.043–0.151) | −0.229–0.338 | 0.28 |

REML random-effects meta-analysis of paired bootstrap deltas (marker minus *ACTA2*; 2,000 resamples). PI-robust = pooled P < 0.05 and the 95% prediction interval excludes zero; amber marks *FN1*, significantly worse than *ACTA2*. *COL1A1* and *COL3A1* span all ten cohorts (GSE47460 *COL1A1* recovered from raw data); *COL1A2*, *COL5A1*, FBLN1, LOX, *SPARC* and *TIMP1* span nine (GSE57338 lacks those transcripts). *LUM*'s advantage is concentrated in early liver fibrosis and is the most heterogeneous (I<sup>2</sup> = 86%).
*Percentiles are within-cohort only. GSE47460 was reprocessed from deposited raw data to recover COL1A1. pct, percentile.*
*Not a clinical guideline. F2+ = F2-F4 vs F0-F1. All evidence is transcriptomic unless stated otherwise. A companion R package, readoutAudit, implements this table and the illustrative sample-size calculation.*

The effect is smaller than post-hoc best-marker selection would suggest (best minus median matrix AUC, 0.028–0.282; Figure 2C). The median matrix AUC remained above *ACTA2* in every cohort, so the compartment signal is real, the best-marker effect is not. Of all 12 matrix markers, five had robust advantages by 95% prediction interval: *COL1A1*, *COL1A2*, *COL3A1*, *COL5A1* and *LUM* (0.199, 0.167– 0.230; I² = 86%), whose advantage is concentrated in the early liver cohorts. *FN1* was worse than *ACTA2* (−0.071, −0.112 to −0.029) and *DCN*, FBLN1, LOX, *POSTN*, *SPARC* and *TIMP1* showed no robust advantage. We therefore do not describe a general matrix-class effect: the signal is specific to fibrillar collagens and lumican.

**Figure 2.**
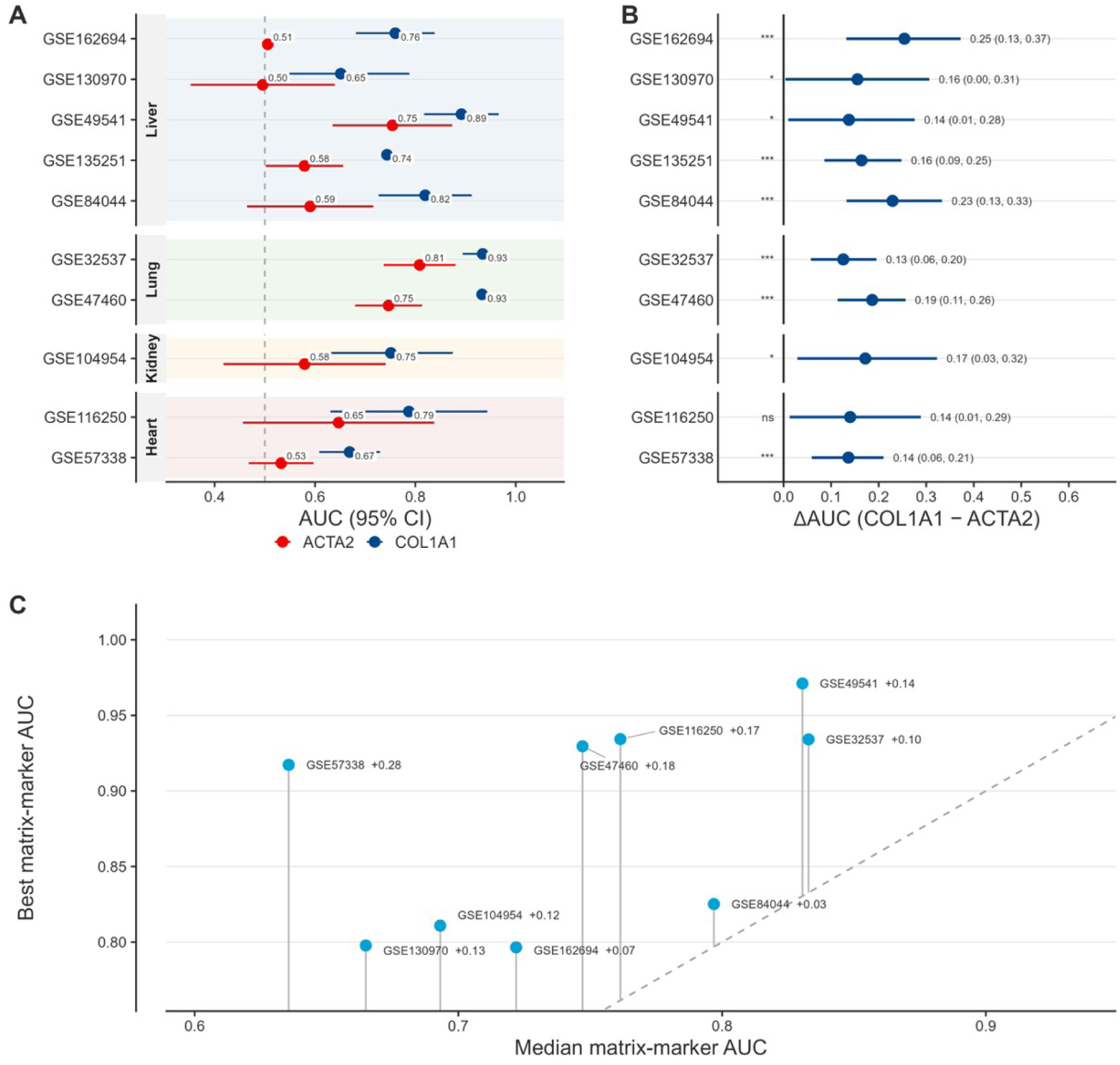
Pre-specified *COL1A1* outperforms *ACTA2*, but post-hoc best-marker selection inflates the effect. (A) AUC (95% CI) for *ACTA2* and *COL1A1* in each cohort in which both were measured, with cohorts grouped by organ (liver, lung, kidney, heart); values are printed beside the markers, the dashed line is AUC 0.5 and intervals are DeLong for both markers. (B) ΔAUC (*COL1A1* − *ACTA2*) with paired bootstrap 95% CIs in the same cohort order; the vertical line marks zero and asterisks give the DeLong P for the paired comparison (***P<0.001, **P<0.01, *P<0.05, ns not significant). (C) Best versus median matrix-marker AUC in each cohort; vertical segments span the winner’s-curse gap (best − median), which is also printed. GSE47460 *COL1A1* was recovered from the deposited raw data. Positive ΔAUC indicates better performance of *COL1A1*.

**Figure 3.**
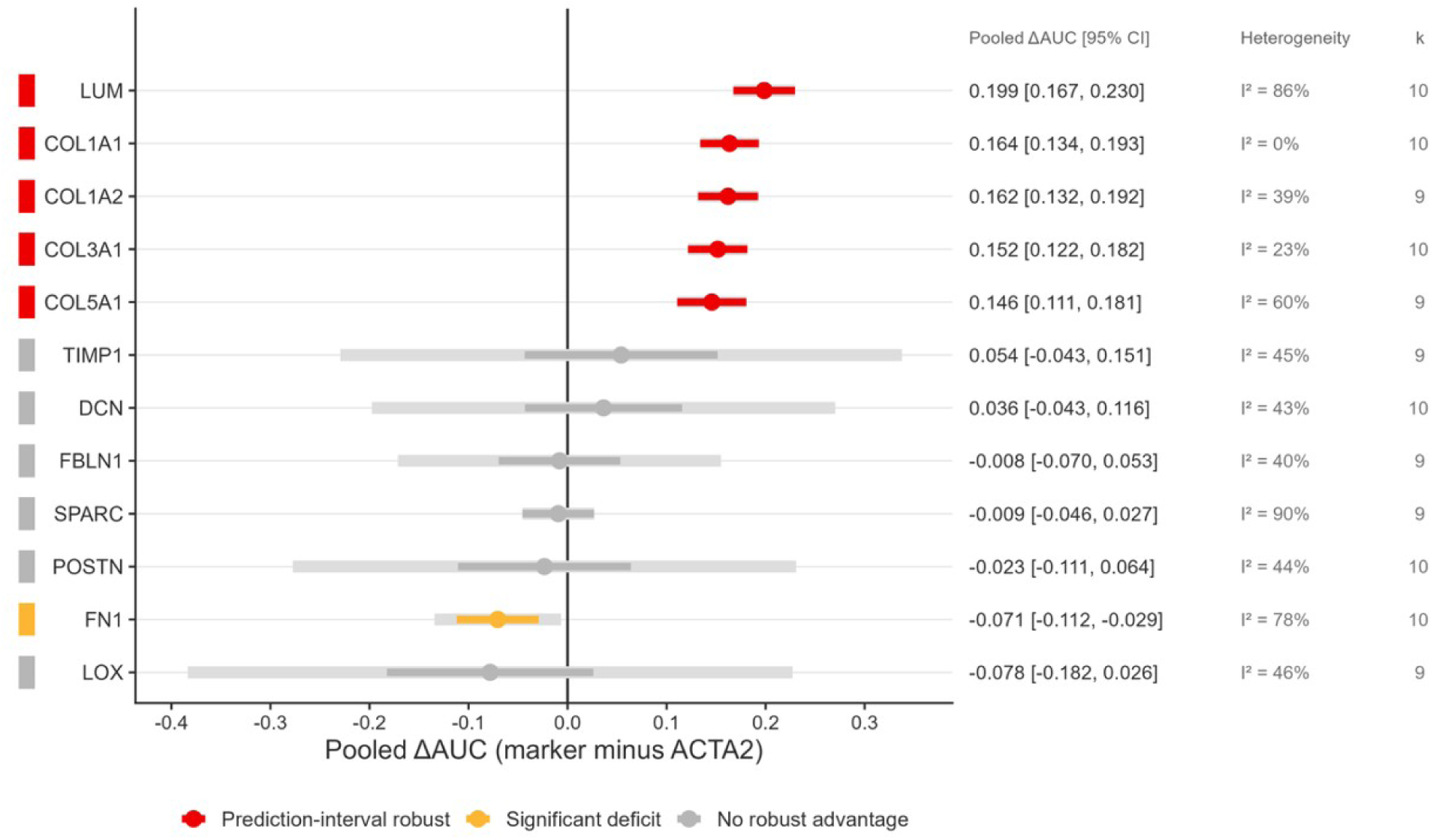
Random-effects meta-analysis of matrix markers across ten cohorts. Points are pooled ΔAUC (marker minus *ACTA2*); thick bars, 95% CI; thin bars, 95% prediction intervals; the columns give the pooled estimate with 95% CI, I², and the number of cohorts (k). Red = prediction-interval robust (*COL1A1*, *COL1A2*, *COL3A1*, *COL5A1*, *LUM*); amber = a significant deficit (*FN1*); grey = no significant advantage. *COL1A1* and *COL3A1* span all ten cohorts (GSE47460 *COL1A1* recovered from raw data); *COL1A2*, *COL5A1*, FBLN1, LOX, *SPARC* and *TIMP1* span nine (GSE57338 lacks those transcripts).

### 3.2 *ACTA2* is uninformative in early F2+ fibrosis and misses most affected patients

In early F2+ fibrosis the weakness became clinically material: *ACTA2* discriminated F2+ from F0–F1 at 0.506 in GSE162694 and 0.496 in GSE130970; *COL1A1* reached 0.760 and 0.651 respectively. At 90% specificity ACTA2 missed 83.0% and 84.0% of F2+ patients versus 80.9% and 60.0% for COL1A1 (Table S17). At F3+ the pattern was intermediate: ACTA2 reached 0.710 (GSE162694) and 0.537 (GSE130970) in the pooled ≥F3 versus F0–F1 contrast, against 0.860 and 0.698 for COL1A1. The relative ranking of *LUM* and *COL1A1* at F3+ was cohort dependent, so we do not claim a stage-specific switch between the two matrix markers; both outperformed *ACTA2* at every stage examined.

Marker levels by stage explained the pattern. In GSE162694, mean *ACTA2* was 9.80 at F0, 9.79 at F1, 9.54 at F2 and 9.73 at F3 before rising to 10.70 at F4; *COL1A1* rose from 8.74 at F0 to 10.72 at F4. On the linear scale, the F4 *ACTA2* level was 88% above F0 and the F2 level was 17% below F0. Spearman correlation with stage was ρ = 0.079 for *ACTA2*. The weak overall correlation reflects the flat F0–F3 segment followed by a terminal F4 rise, not a linear gradient across all stages.

### 3.3 *ACTA2* ranks at the population median in early F2+ fibrosis and rises with stage

Genome-wide ranking placed these AUCs in context (Figure S1; Table S1): in early F2+ fibrosis *ACTA2* sat at the 55.6th (library-corrected; 46.9th on the deposited scale) and 59.0th percentiles, near the population median; *LUM* at the 99.8th and 99.9th, and *COL1A1* and *COL3A1* between the 94.5th and 99.4th. In HBV-related significant fibrosis *ACTA2* rose to the 73.9th percentile; in advanced F3–F4 disease it reached 98.0th, and in the two IPF cohorts 88.6th and 87.1st. Within-cohort stage-specific AUCs (all versus F0–F1) were 0.355, 0.460 and 0.877 in GSE162694; 0.423 and 0.493 in GSE130970 (F4 available for only two patients: AUC 0.537, not plotted); and 0.483, 0.636 and 0.729 in GSE135251. The GSE162694 series was not monotonic across normalisations: F2 0.355–0.406 and F3 0.365–0.460, whereas F4 separated at 0.36–0.88; GSE130970 and GSE135251 rose across stages. The robust statement is a flat-to-low early marker that rises at F4, not a monotonic gradient. We did not compare percentiles across cohorts: GSE135251’s genome-wide null was shifted (*ACTA2* z = 1.99, *MYH11* z = 1.83), though it remains in the discrimination meta-analysis.

Within GSE162694, *ACTA2*’s rank among all genes depended sharply on the stage contrasted: 4.7th percentile for F2 (95% CI 0.4–32.7), 37.7th for F3 (n = 8; 15.5–78.0) and 97.6th for F4 (86.5–99.3). Attribution of *ACTA2* variance moved with stage (Figure 6C): the mural score explained 75% in F0–F1 but 38% in F3, and the myofibroblast score rose from 4% to 58%. Across six cohorts the mural score accounted for most explainable variance (Table S7). The F2 dip was compartment-specific: in GSE162694 the median AUC at F2 versus F0–F1 was 0.43 for mural-category transcripts (*ACTA2* 0.355, *MYH11* 0.430) and 0.35 for hepatocyte markers, whereas myofibroblast/matrix transcripts rose (median 0.66). A confirmatory analysis in GSE130970, a second discovery-set cohort, was registered before execution (OSF 10.17605/OSF.IO/CKESX) and met its pre-specified criteria (mural 0.430, matrix 0.582, hepatocyte 0.427; Table S9) — a confirmation, not an independent replication. A pseudobulk mixing simulation built from real GSE136103 cells gave the same ordering (Figure 6D): *ACTA2* reached an AUC of only 0.71 when myofibroblast content rose ten-fold, whereas *COL1A1* reached 0.76 at a two-fold increase. At the AUC level (Figure 6A), F2 was 0.355 (95% CI 0.236–0.458), below 0.5 and below the genome-wide median. Excluding the 31 histologically normal controls left the estimate essentially unchanged (0.342, 95% CI 0.227–0.463), so the dip is not an artefact of the control definition. Because these percentiles share one genome-wide null, they are comparable within the cohort and not across cohorts.

In a second pre-registered test in five cohorts, four of which have an F2 stratum for the primary contrast and the fifth only the pre-specified advanced contrast (OSF 10.17605/OSF.IO/U3DKJ; Table S10), the matrix criterion was met in all four F2 strata (0.617, 0.650, 0.552, 0.701) but the mural criterion in one (0.397; 0.525–0.609 otherwise), so the registered criterion was not met (H1 1/4, H2 4/4, H3 2/4); the pre-specified advanced contrast was met in four of five cohorts (mural median 0.354–0.794). Across the seven staged cohorts, *ACTA2* at F2 spans 0.355–0.614 and lies below 0.5 in four; the deficit depth did not follow matrix strength. Exploratorily, *ACTA2*’s F2 AUC ranked with the strict mural score across the four cohorts (ρ = 0.80, exact P = 0.17), consistent with *ACTA2* tracking mural. Three deviations are listed with the registration.

### 3.4 Cellular basis: *ACTA2* combines mural and myofibroblast expression

To identify the cellular sources of the bulk signal we examined single-cell detection rates in human liver (Figure 4). Two mesenchymal clusters expressed *ACTA2* in 98.5% and 96.0% of cells and also expressed *CNN1* (52.2% and 34.3%), *MYOCD* (18.8% and 14.2%) and *MYH11* (mean log-normalised expression 2.70 and 1.62), while *PECAM1* and PTPRC were detected in fewer than 4% of cells. These clusters therefore represent mural cells (smooth muscle and pericytes) rather than lymphocytes or endothelium.

**Figure 4.**
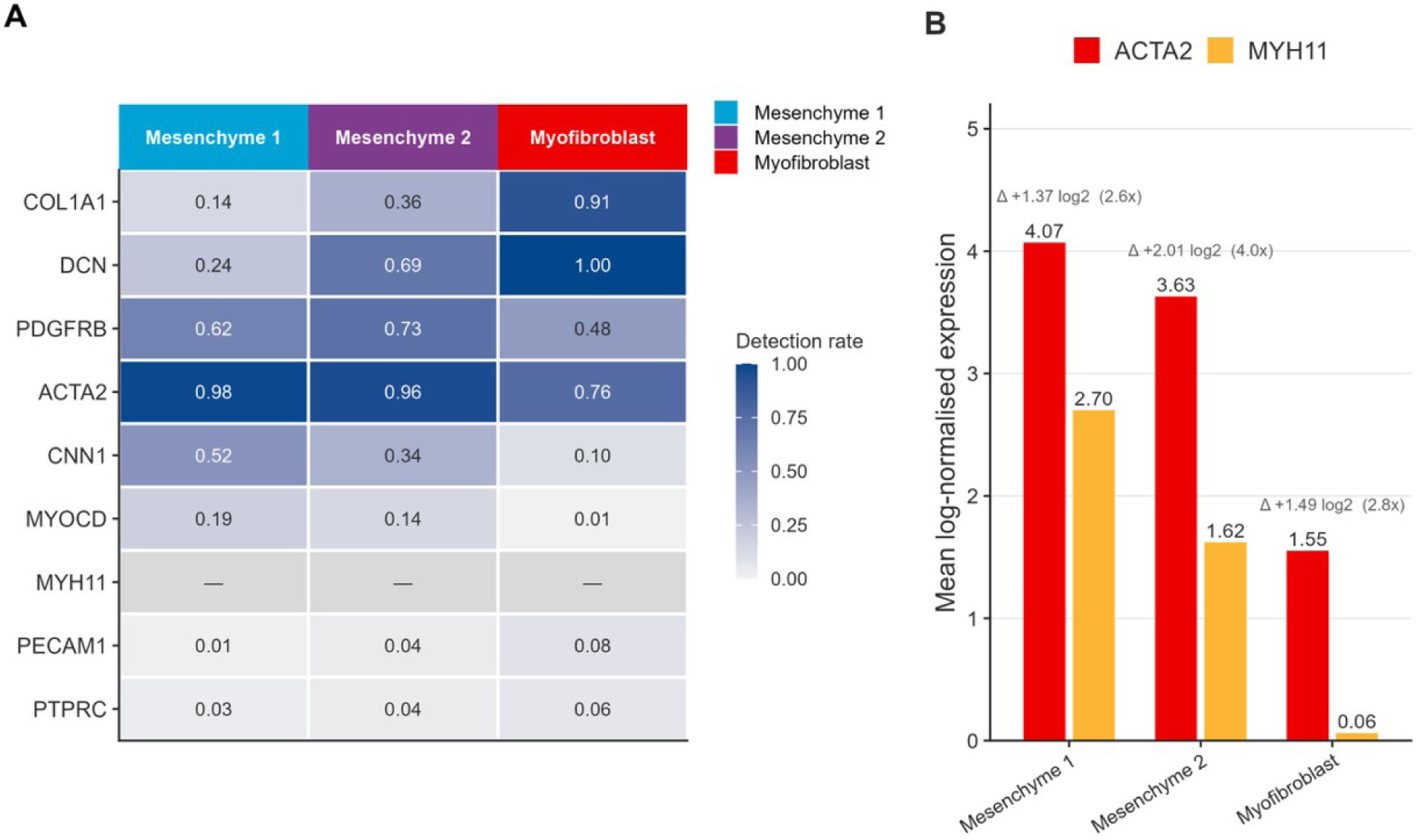
Cellular sources of *ACTA2*, *MYH11* and *COL1A1* in human liver. (A) Detection-rate heatmap for *ACTA2*, *MYH11*, *COL1A1*, *DCN*, *PDGFRB*, *CNN1*, *MYOCD*, *PECAM1* and PTPRC across two mesenchymal clusters and one myofibroblast cluster (GSE136103); the coloured header and its legend identify the three clusters. (B) Mean log-normalised expression of *ACTA2* and *MYH11* in the same clusters, with the log2 difference and fold change printed above each pair; *COL1A1* is not quantified in this single-cell reference and is therefore not shown. Per-cell *ACTA2* concentration in the full-liver GSE115469 reference was 13.82 TPM in HSC/myofibroblasts versus 0.023–0.051 TPM in other lineages (270–600-fold lower; Results).

A separate myofibroblast cluster was defined by *COL1A1* (91.2%), *DCN* (99.7%) and *PDGFRB* (47.8%) detection, with *ACTA2* detected in 75.8% of cells but at lower per-cell level (mean 1.55 vs 4.07 and 3.63 in the mesenchymal clusters). Critically, *MYH11* was essentially absent from this cluster (mean 0.06). The two markers therefore have different cellular distributions: *ACTA2* is expressed by both mural and myofibroblast cells, whereas *MYH11* is restricted to the mural compartment. The dataset does not resolve smooth muscle cells from pericytes, so mural composition is reported at the compartment level.

Both references place *ACTA2* in the mesenchymal lineage but resolve different parts of it. Where mural cells are annotated they dominate: in CD45-sorted GSE136103, 3.2% of CD45-negative cells carried 88.6% of *ACTA2* transcripts, and in whole kidney smooth-muscle clusters accounted for 89.5%. The whole-liver GSE115469 atlas did not capture a mural cluster, so it cannot estimate the mural share; it shows only that *ACTA2* is concentrated in mesenchyme (HSC/myofibroblasts 0.44% of cells; 13.82 TPM per cell, 270–600 times higher than hepatocytes, T/NK, macrophages or endothelium) rather than in parenchyma (hepatocytes 41.5%). Mural cells are abundant in normal tissue and not a major source of new matrix, whereas myofibroblasts expand with fibrosis, so a signal weighted towards the former has a large, relatively stable baseline and a small inducible increment.

Protein-level cell-type evidence was consistent with this attribution. In the PXD027722 human liver cell-type proteome, HSC/myofibroblasts were defined by independent markers (PDGFRA, *DES*, RELN and NGFR) that did not include the target proteins. Relative to hepatocytes they showed 4.1-fold higher *ACTA2*, 4.2-fold higher *COL1A1*, 5.2-fold higher *LUM* and 5.3-fold higher *DCN*; LSEC were intermediate and Kupffer cells were low. These are cell-type proteome data (activated HSC/myofibroblast, not pure quiescent HSC), not a fibrosis-stage cohort, but they show that the target proteins are concentrated in the mesenchymal compartment. HPA normal-liver immunohistochemistry showed vascular and perisinusoidal *ACTA2* staining and weak-to-moderate *COL1A1*/*LUM* staining, consistent with low matrix protein in non-fibrotic liver; this is localization, not fibrosis-stage validation.

### 3.5 Compartment loading and cross-organ context

Across 21,520 and 19,078 genes in GSE162694 and GSE130970, myofibroblast compartment loading was positively associated with the within-cohort F2+ AUC percentile (Spearman ρ = 0.78 and 0.71; permutation P < 1×10⁻⁴; Figure 5). In the independent HBV cohort GSE84044 the relationship replicated (ρ = 0.94; Figure S3), but *ACTA2* itself ranked at the 86.3rd percentile; absolute rank depends on aetiology, the relationship does not. Extending the analysis to eleven cohorts (Table S6), the estimated loading was strongly related to mural-signature reliability (Spearman ρ = −0.96 between Cronbach’s α and Δloading). In the seven cohorts with α ≥ 0.6, *ACTA2* loading was negative in every case (median −0.41); cohorts with α < 0.6 scattered around zero (−0.14 to +0.22). The one end-stage cohort with a reliable signature (GSE14323, cirrhosis versus normal, n = 58, α = 0.67) gave Δloading −0.40, so *ACTA2* remains mural-loaded in cirrhosis. In GSE49541 the deposited matrix collapses low-abundance transcripts (all seven *MYH11* probes at the floor; α = 0.14), and reprocessing from raw CEL restored the *MYH11* scale (4.95) but not the variance needed for a stable estimate; GSE28619 had α = 0.19. An apparent stage-dependent reversal of compartment loading is therefore attributable to signature unreliability, not biology.

**Figure 5.**
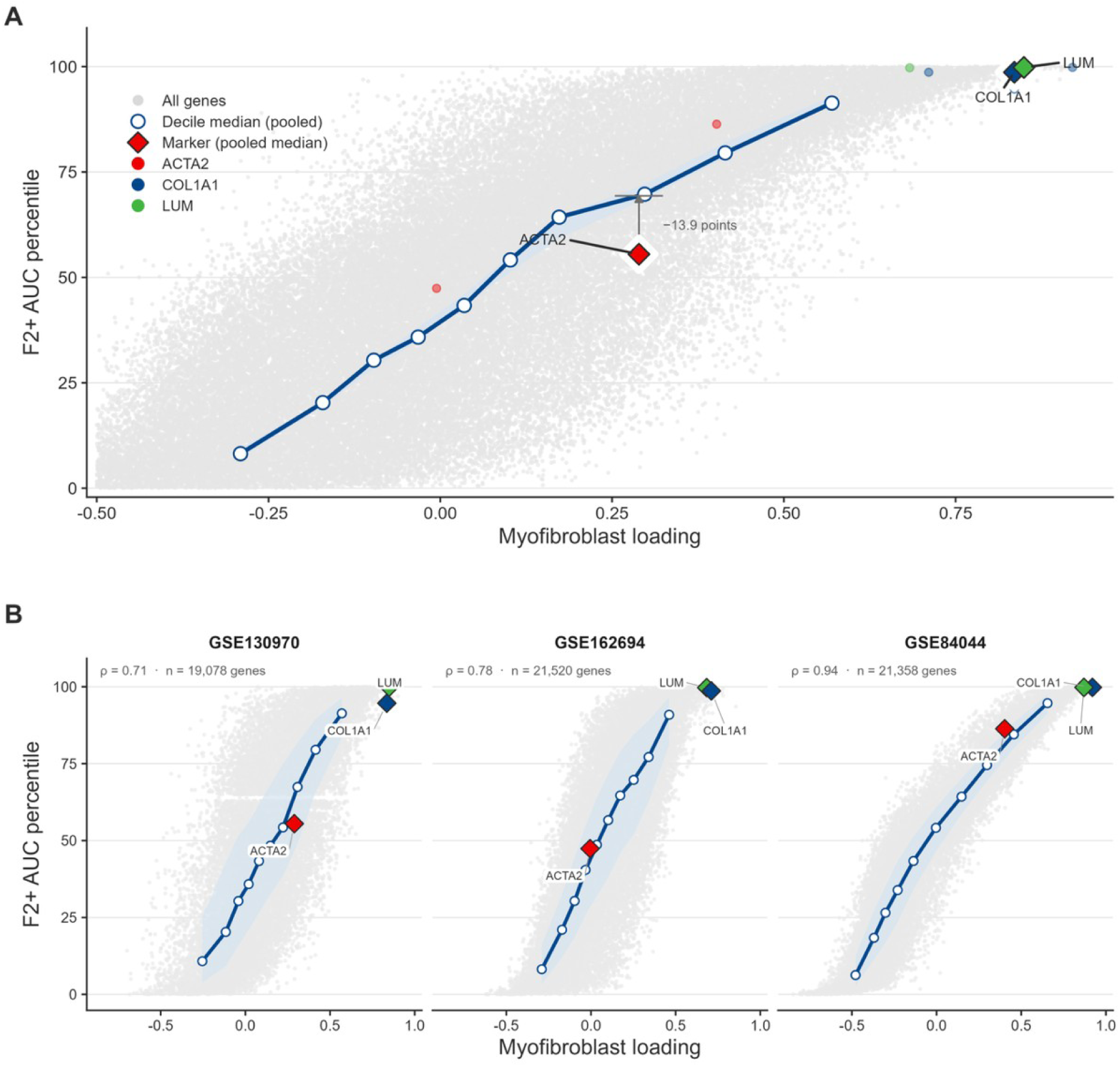
Compartment of origin and early-stage discrimination. (A) Every gene of the three cohorts is shown as a grey point; the blue line joins pooled decile medians with the interquartile band across cohorts, and diamonds mark the pooled position of *ACTA2*, *COL1A1* and *LUM*. The double-headed arrow spans the gap between *ACTA2* and the median of genes with the same loading (13.9 percentile points), marked by the short horizontal bar. (B) The same decile curves for each cohort (blue line, interquartile band) drawn over that cohort’s gene cloud, with the positions of *ACTA2*, *COL1A1* and *LUM* and the gene-level Spearman ρ and gene count. Deciles avoid imposing a linear fit on a bounded percentile; the three-edge mediation correlations are reported in Results.

**Figure 6.**
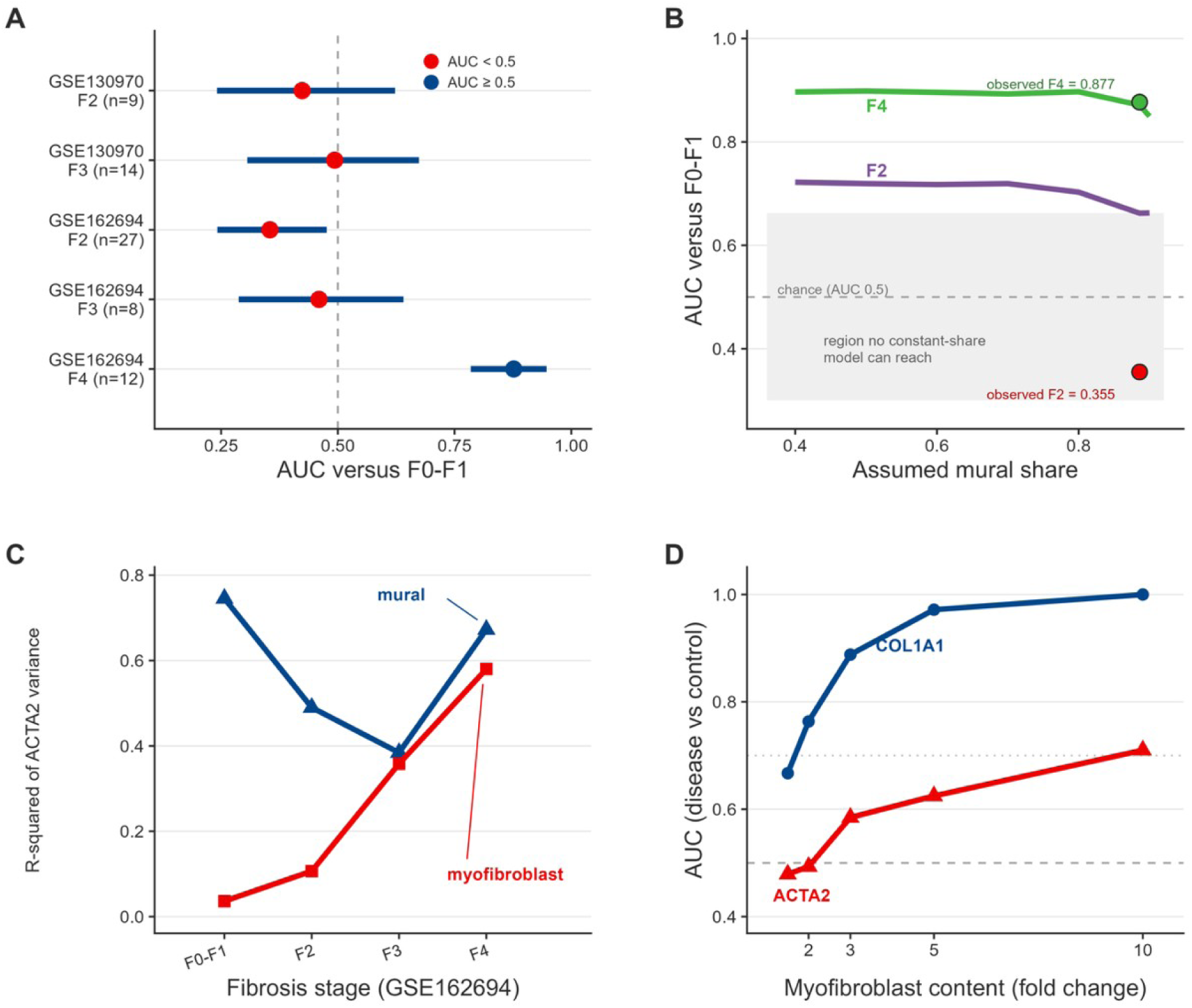
Stage-resolved discrimination and sensitivity to the assumed mural share. (A) *ACTA2* AUC for each stage against F0–F1 in the two MASLD cohorts with F0–F4 staging. Red markers are estimates below the null; the F2 estimate in GSE162694 lies entirely below 0.5. The corresponding pooled F3+ contrast (≥F3 versus F0–F1) gives 0.710 (GSE162694) and 0.537 (GSE130970) for ACTA2, versus 0.860 and 0.698 for COL1A1. (B) Simulated AUC for F2 and F4 as the assumed mural share of bulk *ACTA2* is varied from 0.40 to 0.90, with the mural baseline held constant (an assumption), a myofibroblast component given by the five-gene matrix score, and Gaussian noise calibrated so that the F4 estimate at the observed share (0.886) reproduces the observed 0.877. Even at a 40% share the model cannot reproduce the observed below-null F2 estimate, because a mural baseline held constant cannot produce an AUC below 0.5; in GSE162694 the observed dip coincided with a fall in the compartments that carry *ACTA2* rather than in the fibrotic compartment (Results); a five-cohort pre-registered test confirmed the matrix rise but not the mural fall. (C) Within GSE162694, the proportion of *ACTA2* variance explained by the mural score fell from 0.75 in F0–F1 to 0.38 in F3, while the proportion explained by the myofibroblast score rose from 0.04 to 0.58 in F4. (D) Pseudobulk mixing simulation using cells from GSE136103: bulk samples were generated by drawing real cells at fixed composition (mural 3%), with myofibroblast content raised from 1% to 10%. *ACTA2* required a ten-fold increase in myofibroblast content to reach an AUC of 0.71, whereas *COL1A1* reached 0.76 at a two-fold increase and 0.97 at five-fold. The mural share of *ACTA2* fell from 0.77 to 0.63 over the same range, so the dilution emerges from measured per-cell expression rather than from an assumed share.

In lung and heart (Figure S4), disease-versus-control discrimination was also positive for the myofibroblast score (ρ = 0.62, 0.67, 0.53 and 0.63), but the mural-minus-myofibroblast difference was not consistent across organs. *ACTA2* remained mural-loaded in both organs (AUC 0.809 and 0.729 in lung; 0.647 and 0.533 in heart). Residualising *ACTA2* on *MYH11* did not raise its AUC into the *COL1A1* range, and adding *ACTA2* to a *COL1A1* + *LUM* model produced only a small increment. The kidney deconvolution showed the same compartment economics: proximal tubules were 75.6% of cells but carried 27.9% of *ACTA2*, whereas fibroblasts and myofibroblasts were 2.4% of cells and carried 56.2% (Figure S2; Table S2).

### 3.6 Independent external cohorts

In five external cohorts, selected after the analysis plan was registered and not used in any discovery analysis, *COL1A1* again outperformed *ACTA2* in every case (ΔAUC +0.039 to +0.190; Table S5). The effect was largest where the contrast was graded: fibrosis stage F1–F4 versus none (n = 318; ΔAUC +0.109) and fibrosis ≥1 versus 0 (n = 71; +0.149). It was smallest against end-stage cirrhosis, where both markers saturate (*ACTA2* 0.928, *COL1A1* 0.967; ΔAUC +0.039). ΔAUC therefore tracks contrast strength as well as marker identity, and the external-cohort estimates are somewhat smaller than the pooled discovery value of 0.164.

Within-patient change in two paired biopsy series is shown in Figure S5 and Supplementary Note 2.

### 3.7 Protein-level corroboration

In a public staged liver proteome (72 biopsies: 7 controls, 17 MASL [steatosis without steatohepatitis], 38 MASH without advanced fibrosis [F0–2], 10 MASH with advanced fibrosis [F3–4]),^56^ α-SMA protein reproduced the transcript-level pattern. It discriminated MASH F0–2 from controls with an AUC of 0.357 (95% CI 0.211–0.530) — below 0.5, with an interval crossing chance — and MASH F3–4 versus controls at 0.829 (0.571–1.000). *MYH11* tracked α-SMA at both ends (0.398 and 0.829), consistent with the RNA-level fall and later recovery of mural transcripts. *COL1A1* behaved oppositely at the early end (0.553) but did not clearly exceed α-SMA at the advanced end (0.757), an RNA–protein divergence discussed in Limitations (Table S8).

### 3.8 Mouse generalization

In the mouse, the compartment split held at single-cell resolution (Figure 8A–B): the three mural clusters carried 74.3% of mesenchymal *Acta2* transcripts but 1.5% of *Col1a1*, whereas the fibroblast clusters carried 76.1% of *Col1a1* and 20.9% of *Acta2*. In the CCl4 time series (Figure 8C–D), the fibrillar collagens were induced 5.7–12.2-fold by two weeks, with every treated mouse exceeding every control at every timepoint (exact 3-versus-3 P = 0.1, the minimum attainable with n = 3), whereas the mural markers were unchanged (class median 1.12-fold; *Myh11* 1.06-fold) and *Acta2* rose only 2.0-fold — a small inducible increment on a stable mural baseline, mirroring the human cohorts (*Lum* ρ = 0.47, permutation P = 0.054; *Myh11* ρ = −0.08, P = 0.75).

### 3.9 Robustness, panel performance and trial design

The pooled estimate was insensitive to normalisation: 0.1607 (DESeq2), 0.1638 (CPM) and 0.1605 (mixed; all I² ≤ 1.8%; Table S14), and within GSE162694 the early *ACTA2* estimate stayed near the null on both scales (0.506 DESeq2 versus 0.448 CPM). Formal moderator analyses found no heterogeneity attributable to organ, platform or aetiology (QM P = 0.44, 0.41 and 0.63; Table S16). At 90% specificity, single-marker *ACTA2* detected 11.5–17.0% of F2+ patients across the three liver cohorts (positive predictive value [PPV] 0.40–0.58), whereas a leave-one-out three-gene panel (*COL1A1*, *LUM*, *MYH11*) detected 54.9–60.0% (PPV 0.71–0.87; Table S17). In published antifibrotic trials, the decision-grade endpoints were collagen morphometry, histology or the hepatic venous pressure gradient, never bulk *ACTA2*; the antibody trials in this space were judged on morphometry or pressure, not on α-SMA — simtuzumab (anti-LOXL2) on 96-week collagen morphometry or HVPG, which it failed to improve (Table S19). A GTEx V10 baseline recheck confirmed the mural-weighted tissue gradient of *ACTA2* (whole blood 4.7 to aorta 4,639 TPM, a 981-fold span; healthy liver 21 versus *COL1A1* 16; Table S18). In a random sample of the ACTA2 literature, 45.7% of publications (42 of 92; 95% CI 35.9–55.8) reported the marker as a quantitative endpoint (Table S13).

### 3.10 Spatial validation

Spatial transcriptomics confirmed the two-compartment mechanism (Figure 7; Supplementary Note 4). In the pre-registered CosMx addendum (11 staged sections; OSF 10.17605/OSF.IO/27MVH) and an independent re-analysis, *ACTA2* prevalence rose with stage (log2 1.94 to 2.36) while per-cell *ACTA2* intensity did not change (1.10 in both; P = 0.89), whereas *COL1A1* intensity rose (1.31 to 1.40).^57,58^ The same decomposition held in 33 staged Visium biopsies (*ACTA2* prevalence 3.20 to 4.29; intensity 1.26 to 1.40; *COL1A1* intensity 1.40 to 2.17).^59^ Compartment attribution was resolution-dependent: mural-side in 9 of 11 CosMx single-cell sections but only 10 of 33 Visium spots (sign test P = 0.035), reverting to mural-side at 400–800 µm aggregation (13 of 19; P = 0.019). Discrimination was not established at these sample sizes: section-level AUCs were uninformative (*ACTA2* 0.46, *COL1A1* 0.50), and although biopsy-level late-versus-early AUCs were high (*ACTA2* 0.81, collagen score 0.94), the single-marker *COL1A1* advantage was not (ΔAUC +0.08, 95% CI −0.14 to 0.35; P = 0.46). The spatial evidence therefore validates the mechanism, not the discrimination gap. In an independent imaging-based dataset (MERFISH; 317-gene panel; 575,711 cells from three healthy and three fibrotic livers),^60^ hepatic stellate cells carried 39.4% of *ACTA2* transcripts in healthy liver but only 16.0% in fibrotic liver, whereas their *COL1A1* share stayed high in both (67.4% and 51.5%); hepatocyte classes carried 39.3% of *ACTA2* in healthy and 65.6% in fibrotic liver (Figure 7F).

**Figure 7.**
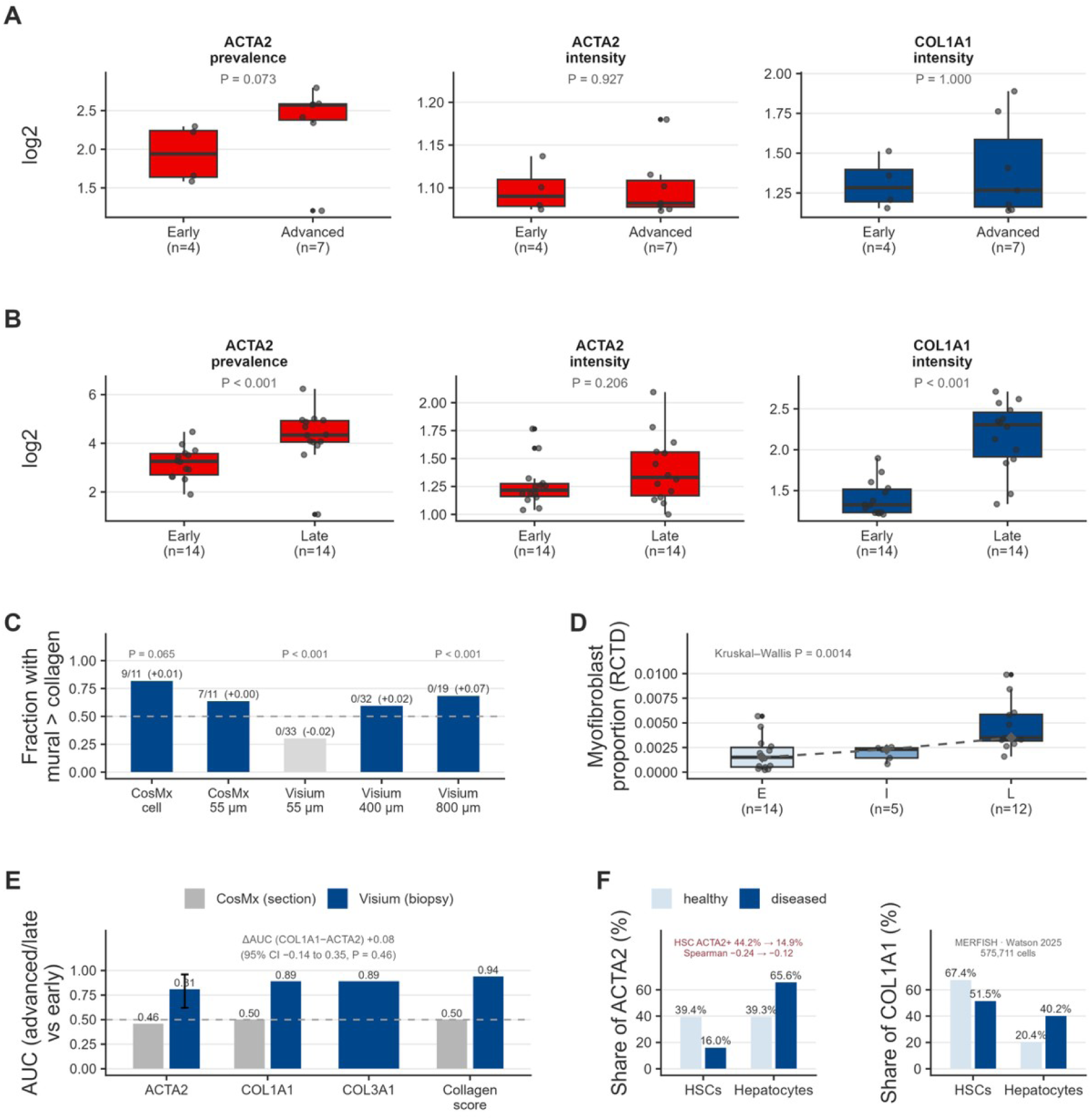
Spatial validation of the two-compartment mechanism. (A) CosMx GSE312698 (11 staged sections): *ACTA2* prevalence, *ACTA2* per-cell intensity and *COL1A1* intensity in early (n = 4) versus advanced (n = 7) sections (Wilcoxon). (B) Visium UQeSpace (33 staged biopsies): the same decomposition for early (F0–F1, n = 14) versus late (F3b–F4, n = 14) biopsies. (C) Resolution dependence: the fraction of sections/biopsies in which *ACTA2* co-varies more with the mural than with the collagen score, at single-cell (CosMx), 55 µm, 400 µm and 800 µm (Visium) resolution, with the mean difference in Spearman ρ (sign tests against 0.5). (D) RCTD deconvolution of the Visium biopsies: myofibroblast proportion by stage (E/I/L, n = 14/5/12; Kruskal–Wallis P = 0.0014; dashed line joins group medians). (E) Discrimination: section-level AUCs (CosMx, advanced versus early; uninformative, exact P > 0.8) and biopsy-level AUCs (Visium, late versus early; *ACTA2* 0.81 with 95% CI, *COL1A1* 0.89, collagen score 0.94); the single-marker *COL1A1*-minus-*ACTA2* ΔAUC was not established (+0.08, 95% CI −0.14 to 0.35, P = 0.46). (F) MERFISH (Watson et al., Nat Commun 2025; 575,711 cells, three healthy and three fibrotic human livers): share of total *ACTA2* and *COL1A1* transcripts by cell class — hepatic stellate cells carry 39.4% (healthy) and 16.0% (fibrotic) of *ACTA2* but 67.4% and 51.5% of *COL1A1*, while hepatocyte classes carry 39.3% and 65.6% of *ACTA2*; within stellate cells the *ACTA2*-positive fraction falls from 44.2% to 14.9% and *ACTA2* is anti-correlated with *COL1A1* per cell (Spearman −0.24 healthy, −0.12 fibrotic). Boxes are medians and interquartile ranges; points are individual sections or biopsies.

**Figure 8.**
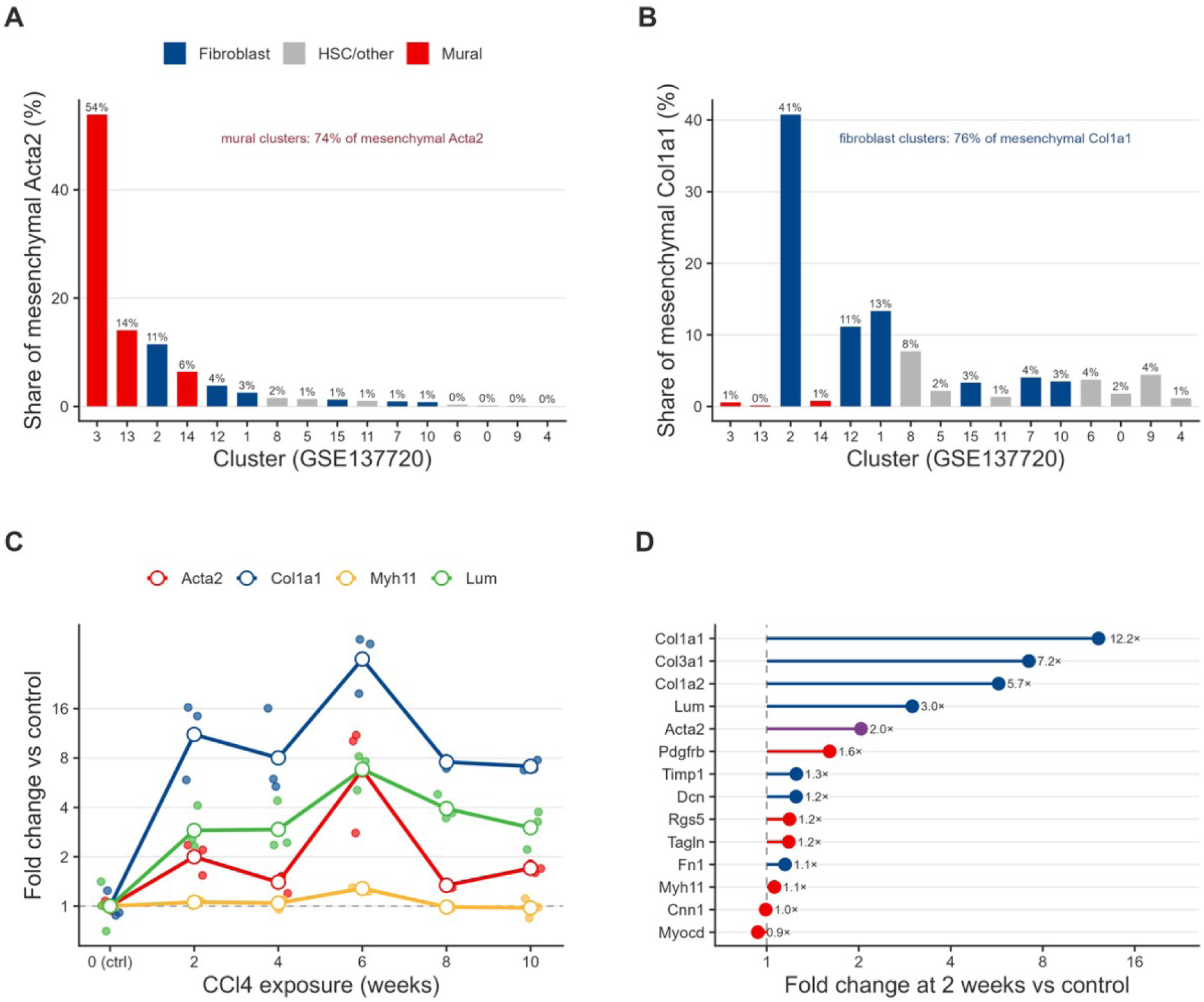
Mouse generalization. (A, B) GSE137720 mouse liver mesenchyme (30,946 cells): each cluster’s share of total mesenchymal *Acta2* (A) and *Col1a1* (B); mural clusters carry 74.3% of *Acta2*, fibroblast clusters carry 76.1% of *Col1a1*. (C) GSE222576 CCl4 time series (n = 3 per timepoint): fold change versus control for *Acta2*, *Col1a1*, *Myh11* and *Lum* (means with individual mice). (D) Week-2 fold induction by class (lollipop plot on a log2 axis, reference 1×): fibrillar collagens 5.7–12.2-fold, *Acta2* 2.0-fold, mural markers ≈1.1-fold; the cluster IDs of (A, B) follow the deposited GSE137720 annotation.

Within hepatic stellate cells, *ACTA2* and *COL1A1* were anti-correlated per cell (Spearman −0.24 healthy, −0.12 fibrotic) and the *ACTA2*-positive stellate-cell fraction fell from 44.2% to 14.9% (Figure 7F). Compartment mixing of *ACTA2* therefore worsens with fibrosis, while *COL1A1* remains concentrated in the fibrotic compartment.

## 4. Discussion

Across ten cohorts from four organs and five diseases, pre-specified *COL1A1* outperformed *ACTA2* in every cohort measured (pooled ΔAUC 0.164; I² = 0%). The effect is smaller than post-hoc best-marker selection would suggest, and the robust advantage was confined to fibrillar collagens and lumican, not the whole matrix class. In early F2+ liver fibrosis *ACTA2* was indistinguishable from an average gene. *ACTA2* is not merely late: bulk *ACTA2* is a compartment-mixed readout combining a high mural baseline with a smaller, inducible myofibroblast signal. In early disease the mural component dominates; as myofibroblasts expand, the inducible component becomes visible. This is a problem of readout validity, not of marker class.

The conventional F2+ endpoint is itself part of the problem. In GSE162694, *ACTA2* fell below the null for F2 (AUC 0.355) and far above it for F4 (0.877); pooling F2–F4 against F0–F1 averages these opposite behaviours into an apparently neutral 0.506. F2+ enrichment therefore combines a stage at which the marker runs backwards with one at which it performs well, concealing both. Stage-resolved estimates, not the binary endpoint, are what a readout decision should rest on. The mural signal re-emerges at the advanced end: the pre-specified mural hypothesis (F3–F4 versus F0–2) was met in GSE276114 (0.794) and in four of five staged cohorts (Table S10).

The compartment share is not a universal constant. In the CD45-sorted GSE136103 reference, mural cells were a median 3.2% of CD45-negative cells (0.06–27.6%) but contributed 88.6% of *ACTA2* transcripts, the quantitative counterpart of the single-cell *ACTA2*–ECM anti-correlation reported across the same four organs.^28^ In the GSE202379 single-nucleus atlas, *MYH11*-expressing nuclei contributed only 2–5% of *ACTA2*, consistent with cytoplasmic loss in nuclear preparations. A fixed-share model predicts +0.08 log2 for *ACTA2* between F0 and F4, versus the observed +0.90; per-cell induction in the myofibroblast compartment accounts for the difference. A share-sensitivity simulation shows that a constant mural baseline cannot produce an AUC below 0.5, even at a 40% share (Figure 6B). A two-compartment generative model built from the measured per-cell parameters reproduces the flat-early, late-jump shape of the observed trajectory (simulated F2/F3/F4 0.51, 0.53, 0.94 versus observed 0.355, 0.460, 0.877; Figure S7) but, with a constant mural baseline, cannot reach the observed F2 dip, which therefore requires the mural fall documented in Figure 6C. Which compartment falls is less settled than the discovery analysis suggested. In GSE130970 and GSE162694 mural and hepatocyte transcripts fell together at F2 while matrix transcripts rose, but the five-cohort pre-registered test reproduced only the matrix arm (4/4 versus 1/4). The F2 dip is therefore cohort-conditional, consistent with sampling variation and unmeasured biopsy composition. What survives across cohorts is the ordering: matrix transcripts rise at F2 wherever *ACTA2* underperforms, and the F4 myofibroblast surge reverses the direction in every cohort examined. The correct claim is a stage- and context-dependent mixing, not a universal dilution constant.

Our framework concerns bulk transcriptomic readouts, not cell-surface targeting. *CD248*, a subset-restricted surface mechanosensor in renal fibrosis, shows that specificity is achievable when a marker is confined to the compartment that expands.^26^ The two questions are complementary: surface targeting solves delivery, whereas compartment attribution in bulk data solves readout selection. We operationalise this as a compartment-matched readout audit (CMRA; Table S20): attribute the compartment, check stage coverage, benchmark against a pre-specified competitor, and audit the decision value and robustness. *CD248* serves as a positive control from an expanding subset, whereas *ACTA2* is shared with a mural compartment that expands only late.

The same reasoning applies to trial design. The implied sample size for an *ACTA2* endpoint ranged from undefined to approximately 390,000 patients per arm depending on normalisation, whereas *COL1A1* required 160–200 per arm (Table S15). These calculations are illustrative and assume a linear marker–component relationship, not a validated design tool. The instability is the point: an endpoint whose implied sample size moves across orders of magnitude cannot be rescued by adding patients. Table S20 translates these observations into readout-selection guidance; it is not a clinical guideline.

Limitations. All discovery analyses use public bulk transcriptomes; there is no new prospective cohort or human tissue validation. Protein-level evidence is confined to one public staged proteome (MSV000094959; Results 3.7). It reproduces the early-failure and mural-covariation findings, but four caveats apply: staging is binary, so the F2-specific deficit cannot be tested; the early comparison rests on seven controls and its 95% interval crosses chance (0.211–0.530); abundances are normalised to ACTG1, and re-normalising to the full-proteome median or *ALB* left key comparisons unchanged (early *ACTA2* 0.496, 0.353; *COL1A1* exceeded *ACTA2* throughout); and α-SMA exceeded *COL1A1* at the advanced end, inverting the transcript-level ordering at F3–4, consistent with *COL1A1* being secreted and matrix-sequestered while α-SMA is intracellular, though untested. The near-equality of the early protein AUC (0.357) and the transcript F2 AUC (0.355) reflects different contrasts, not replication. *ACTA2* encodes α-smooth muscle actin, placed by the Human Protein Atlas in the ‘smooth muscle cells - muscle contraction’ cluster,^61^ so the protein’s mural weighting is at least that of the transcript.^55^ The single-nucleus atlas (GSE202379) lacked a mural class and too few nuclear *ACTA2* transcripts to estimate the share; the two shares are never pooled. Sex and gender were not analysed: donor sex is annotated in the deposited metadata of a subset of the cohorts only, and in forms that could not be harmonised across datasets; gender identity is not recorded in any of them. The cohorts were not powered to detect sex-specific differences in discrimination, so all analyses were performed without sex stratification, which limits the generalisability of the estimates. Race and ethnicity were also not analysed: these variables are rarely annotated in the deposited metadata and are not harmonisable across cohorts, and the contributing cohorts are drawn from European and East Asian populations, so the estimates may not apply to other ancestral groups.

The compartment analysis is a gene-level association, not a causal test. A post hoc analysis of sample-level coupling was heterogeneous (corrected Δβ 0.15, 95% CI 0.03–0.28; I² = 79%) and driven by GSE162694; it is in Supplementary Note 3 and Figure S6, and not used as evidence. The analysis plan was registered retrospectively (OSF, submitted 30 November 2026), and the sample-level analysis was added after the plan was fixed; one confirmatory analysis (the GSE130970 stage-resolved decomposition) was registered prospectively before execution (OSF 10.17605/OSF.IO/CKESX),^62^ and a five-cohort test registered afterwards did not confirm the mural arm (H1 1/4; OSF 10.17605/OSF.IO/U3DKJ). Those cohorts differ in design (FFPE, stage enrichment, mixed aetiology); the F2 arm is small, but a uniform discovery-size mural deficit (ΔAUC 0.07) would have met the criterion with probability 0.97, so the failure reflects heterogeneity, not power. Obesity could not be assessed (only one cohort reports body-mass index, and all its samples are obese), biopsy vascular content is unrecorded, and comparison with FIB-4 or NFS was impossible because no deposited cohort carries the required laboratory fields. External lung, kidney and heart cohorts are disease-versus-control comparisons, not fibrosis staging. No survival or treatment-response analysis was possible because the public cohorts lack follow-up fields. We excluded a Crohn’s disease cohort (GSE192786; 19 fibrotic versus 21 non-fibrotic biopsies): neither marker discriminated (*COL1A1* 0.341, *ACTA2* 0.484), the mural score was higher in the fibrotic group (0.677), as expected for muscularis hyperplasia, and mural-signature reliability was unacceptable (α = 0.16).

Bulk *ACTA2* is a compartment-mixed readout of fibrosis, not a pure marker of the fibrotic process. In early F2+ disease a high mural baseline dilutes the inducible myofibroblast signal, so *ACTA2* performs near chance and at 90% specificity misses most affected patients; it becomes a top-ranked marker only once fibrosis is advanced. Collagen markers matched to the expanding compartment, particularly *COL1A1*, are preferable for early detection; *LUM* has the largest pooled advantage but is heterogeneous and concentrated in early liver. Across genes, myofibroblast loading was consistently associated with early-stage discrimination; *ACTA2* lay at or below the local median depending on cohort. These findings argue for compartment-aware readout selection in fibrosis research and for collagen-based pharmacodynamic endpoints in early antifibrotic trials.

## Declarations

### Contributors

M. Wang conceived the study, performed the analyses and wrote the manuscript; M. Zhang contributed cohort curation and statistical review; R. Shen contributed single-cell and marker-score analyses; Y. Wang, Y. Zhou and Y. Sun contributed to data interpretation and revision of the manuscript. All authors approved the final version. M. Wang and M. Zhang directly accessed and verified the underlying data reported in the manuscript; all authors confirm that they had full access to all the data in the study and accept responsibility to submit for publication.

## Data Availability

All datasets analysed are publicly available under the accessions listed in Table 1 (GEO, ArrayExpress, ProteomeXchange, GTEx) and can be downloaded without restriction. Derived summary tables, the analysis code and the readoutAudit R package implementing the compartment-matched readout audit (CMRA) are available at GitHub (https://github.com/xiaopigang/readoutAudit, release v1.0.0) and archived on Zenodo (doi:10.5281/zenodo.24962080; concept DOI 10.5281/zenodo.24962079). The written analysis plan and the pre-registered decision rules are archived at OSF (doi:10.17605/OSF.IO/27MVH; doi:10.17605/OSF.IO/CKESX; doi:10.17605/OSF.IO/U3DKJ).

## Acknowledgments

Not applicable.

## Data sharing

All datasets analysed are publicly available under the accessions listed in Table 1 and can be downloaded from the cited repositories (GEO, ArrayExpress, ProteomeXchange and GTEx) without restriction, so all underlying data are available from the date of publication. Data generated in this study — the derived summary tables reported in the supplementary tables and figures, the analysis code, and the readoutAudit R package implementing the CMRA checklist (functions readout_guidance, audit_auc, winner_curse and trial_n_auc, with a Shiny interface) — are available at GitHub (https://github.com/xiaopigang/readoutAudit, release v1.0.0) and archived on Zenodo (version 1.0.0, doi:10.5281/zenodo.24962080; concept DOI 10.5281/zenodo.24962079). Related documents — the written analysis plan, the decision rule for the compartment-loading test and the spatial addendum protocol — are archived at OSF (doi:10.17605/OSF.IO/27MVH; doi:10.17605/OSF.IO/CKESX; doi:10.17605/OSF.IO/U3DKJ). All of these materials will be available from the date of publication, openly and without a data-use agreement; no application, proposal or investigator support is required.

## Ethics

This study used publicly available, de-identified data; no new human participants or animal experiments were involved, and ethics approval was not required.

## Patient and public involvement

Not applicable; this study used publicly available data and had no patient partners.

## Declaration of generative AI and AI-assisted technologies

The authors used an AI assistant (DeepSeek; model DeepSeek-V4) to help draft and revise the text and to write and debug analysis code. All statistical results were produced by the authors from the deposited public datasets, and every number reported in the manuscript was re-derived from the archived outputs and checked by two authors (M. Wang, M. Zhang). The authors reviewed and take full responsibility for the content of the publication.

---

Supplementary Figure S1. Within-cohort genome-wide ranking of *ACTA2* and matrix markers. Each cell is the percentile of a marker within its own cohort; percentiles are not compared across cohorts. GSE162694 is shown on its deposited scale (*ACTA2* 46.9th percentile); the library-corrected re-analysis used for Table 2 gives 55.6th.

Supplementary Figure S2. Kidney deconvolution of the diabetic-nephropathy single-cell reference. (A) Estimated cell-type proportions and (B) each cell type’s share of total *ACTA2* expression. Fibroblasts and myofibroblasts account for 2.4% of cells but 56.2% of *ACTA2* expression, whereas proximal tubules account for 75.6% of cells but 27.9% of *ACTA2*.

Supplementary Figure S3. External validation in the HBV liver cohort (GSE84044). Each point is a gene plotted by its compartment-loading difference (myofibroblast minus mural) against its within-cohort AUC percentile for significant fibrosis (S≥2); the grey line joins the median of each loading bin. Across 21,358 genes the loading difference and the percentile were correlated (Spearman ρ = 0.85; ρ = 0.94 for myofibroblast loading alone, as in Figure 5). *ACTA2* has a negative loading difference (−0.11) yet sits at the 86.3rd percentile, whereas *COL1A1* (0.95) and *LUM* (0.82) sit at the top right (99.8th percentile for both).

Supplementary Figure S4. Non-liver validation. Each panel shows every gene in a lung or heart cohort (grey points), the median disease-versus-control AUC percentile of each myofibroblast-loading decile (blue line, interquartile band) and the position of *ACTA2*, *COL1A1* and *LUM*. Decile medians span only the central range of the loading distribution; *COL1A1* and *LUM* lie in its upper tail (loading 0.6–0.7), beyond the outermost decile, and sit on the extension of the same trend. ρ is the gene-level Spearman correlation between loading and percentile. *ACTA2* lies at or above the loading-implied curve in all four cohorts.

Supplementary Figure S5. Paired marker change in two biopsy series. (A) GSE106737, 21 pairs, all with histological improvement. (B) GSE83452, 20 patients with NASH resolution and 17 with persistent NASH. Thin lines join each person’s *ACTA2* and *COL1A1* changes; thick bars are medians with 95% bootstrap CIs (2,000 resamples). No marker changed significantly after Benjamini–Hochberg correction in either series.

Supplementary Figure S6. Exploratory sample-level co-expression. Stage-stratified Spearman correlations between bulk *ACTA2* and *MYH11* or *COL1A1* in GSE162694 (left), GSE130970 (middle) and GSE135251 (right). ρ is shown beside each point (*MYH11* left, *COL1A1* right), the number of samples (n) at the bottom of each panel, and bars are 95% CIs (Fisher z). The GSE162694 pattern did not replicate in the two independent cohorts; the analysis is exploratory and is not used as primary evidence.

Supplementary Figure S7. Two-compartment generative model versus observed stage AUCs. The model is built from measured per-cell parameters (mural share of *ACTA2*, per-cell myofibroblast induction) with a constant mural baseline; the shaded band is its simulation range. It reproduces the flat-early, late-jump shape (F2/F3/F4 0.51, 0.53, 0.94) but not the observed F2 dip (0.355), which requires the mural fall of Figure 6C.

Supplementary Figure S8. Cohort identification and disposition. Identification: a GEO database search (3,152 records; liver 903, lung 650, kidney 975, heart 624) plus 20 records snowballed from review reference lists and GEO cohort records. Title-level screening of the 3,152 search-arm records excluded 2,896 (1,547 not bulk tissue transcriptomes, 1,023 with fewer than 50 samples, 115 with no fibrosis contrast, 211 duplicate or otherwise non-eligible), leaving 256 search-arm records; with the 20 snowballed records, 276 records were assessed. The ten discovery cohorts of Table 1 (all snowballed) meet the Methods 2.1 criteria; five cohorts identified after registration were examined separately (Table S5); five pre-registered replication cohorts are in Table S10. Orthogonal platforms: spatial (CosMx, 11 sections; Visium, 33 biopsies; 52 human-liver spatial series screened, of which two GeoMx series were newly checked and excluded — GSE255312 lacks stage annotation, GSE287826 captures CK8/18+ hepatocytes only), staged proteome (72 biopsies), GTEx (n = 226). Documented exclusions: GSE49541 restricted to F3–F4; GSE57338 lacks six matrix transcripts; GSE202379 single-nucleus; mouse GSE237384 has no sham arm.

