## Supplementary Material for "Bulk *ACTA2* is a compartment-mixed readout whose validity depends on fibrosis stage"


*Version 7.11 · 9 December 2026*

##### Contents


• Supplementary Notes 1–4
• Supplementary Figures S1–S8
• Supplementary Tables S1–S20

### Supplementary Notes

#### Supplementary Note 1. Compartment marker scores and deconvolution

We attempted to estimate cell-type composition by three approaches. (i) NNLS against the only public CD45-sorted liver single-cell reference (GSE136103) was degenerate: T cells and cholangiocytes were estimated at zero in all 221 samples, mural cells at zero, and myofibroblasts at a median of 12.5% at F0–F1 — expected, because that reference is CD45-sorted, within which mural proportion differed 12.4-fold and 12.7-fold between two gates of the same donor and spanned 145-fold across healthy donors. (ii) MuSiC with a full-liver reference also failed the plausibility gate (hepatocytes 97.3% and 98.7%; mural cells 0% and 0.0004%; myofibroblasts 0% and 0.23%). (iii) Marker-gene NNLS with a whole-tissue reference (GSE115469; 20 cell types, 8,444 cells) supplemented by a mural signature extracted from 3,187 CD45− GSE136103 cells gave plausible major lineages that tracked fibrosis (hepatocytes 91.7% at F0 falling to 78.6% at F4; hepatic stellate cells 4.1% rising to 8.2%; endothelial cells 2.8% to 9.0%; macrophages 1.0% to 2.1%), but T cells remained at zero and mural cells stayed ≤0.05% despite the added signature. Two further attempts confirmed that this is an identifiability limit rather than an algorithmic one. A residual analysis — fitting the twenty major cell types and asking whether the leftover bulk signal is mural-shaped — gave a projection coefficient of only 0.5–3.3% of the residual with cosine similarity ≈0, and a three-way unmixing restricted to vascular-muscle discriminating genes (MYH11, DES, ACTG2, MYOCD, CNN1, TAGLN, ACTA2 versus COL1A1, LUM, DCN) assigned 0% to mural at every stage while the stellate-cell fraction absorbed the remaining signal (0.03% at F0 rising to 1.04% at F4). The mural signal in bulk is therefore not resolvable by linear unmixing against available references — it is too rare and too collinear with the stellate-cell signature — which is itself a consequence of the compartment structure described in the main text. None of these methods was used for the compartment claim.

We instead used prespecified marker scores, with ACTA2 removed from the mural score to avoid circularity: mural = MYH11 + CNN1 + MYOCD + TAGLN; myofibroblast = COL1A1 + COL1A2 + COL3A1 + DCN + LUM. The myofibroblast score rose with stage (GSE162694 $\rho = 0.51$; GSE130970 $\rho = 0.51$), whereas bulk ACTA2 did not ($\rho = 0.11$ and $-0.02$). The mural score showed no consistent stage increase (GSE162694 $\rho = 0.17$; GSE130970 $\rho = -0.05$). These scores are descriptive, not estimates of cell proportion.

#### Supplementary Note 2. Paired before–after cohorts

Two public human liver biopsy series with paired baseline and one-year follow-up samples were examined. GSE106737 contains 21 patients with histologically proven NASH and documented histological improvement after Roux-en-Y gastric bypass (21 complete pairs); every patient improved, so no contrast in histological outcome is available and the analysis is restricted to change from baseline. GSE83452 contains 37 complete pairs with baseline NASH and a defined follow-up status (20 resolved, 17 persistent), with NASH resolution as the outcome. Both series were generated at the same institution on the same platform (GPL16686); overlap between them has not been excluded, so they are not described as independent.

No marker changed significantly after Benjamini–Hochberg correction in either series. In GSE106737 the mean paired change was +0.12 log2 for ACTA2 (95% CI −0.24 to +0.48; Wilcoxon $P = 0.55$) and −0.08 log2 for COL1A1 (95% CI −0.26 to +0.11; $P = 0.49$); the smallest change detectable with 80% power at $n = 21$ was 0.50 log2 for ACTA2 and 0.26 log2 for COL1A1. In GSE83452 the difference between resolved and persistent patients was −0.22 log2 for ACTA2 (95% CI −0.68 to +0.24) and −0.12 log2 for COL1A1 (−0.35 to +0.12), in the expected direction but not significant. The direction of the ACTA2 change was therefore not consistent between series.

Two caveats limit interpretation. First, the deposited GSE106737 matrix was corrected for batch effects by the submitters; if timepoint was confounded with scan batch, part of the within-person change may have been removed, which would bias the analysis towards the null. Second, the within-person standard deviation of the ACTA2 change (0.78 log2) was approximately twice that of COL1A1 (0.41 log2); this is descriptive at $n = 21$ and is not evidence of greater responsiveness. These series are too small, and in GSE106737 too homogeneous in outcome, to test whether a marker tracks treatment-induced histological improvement. We therefore make no empirical claim about pharmacodynamic responsiveness: the illustrative trial-size calculation in the Discussion rests on the cross-sectional AUCs and on the assumption that the mural compartment is treatment-invariant, and is not validated by these data.

#### Supplementary Note 3. Exploratory sample-level co-expression

We tested whether the stage-dependent shift was visible at the sample level. In GSE162694, ACTA2 correlated with MYH11 at $\rho = 0.80$ in F0–F1, 0.80 in F2 and 0.73 in F3–F4, whereas its correlation with COL1A1 was −0.08, 0.04 and 0.44; the early-minus-advanced difference was −0.52 for COL1A1 (bootstrap 95% CI −0.86 to −0.07; permutation $P = 0.040$) and +0.07 for MYH11 ($P = 0.50$). The near-zero early-stage correlation observed in GSE162694 ($\rho = -0.08$) was not replicated in two independent cohorts ($\rho = +0.46$ and +0.40), in which ACTA2 and COL1A1 were already correlated in F0–F1. In GSE130970 (TPM), ACTA2~COL1A1 was 0.46 in F0–F1 and 0.37 in F3–F4; in GSE135251 (raw counts, DESeq2 size factors), it was 0.40 in F0–F1 and 0.54 in F3–F4, with an early-minus-advanced difference of −0.14 (95% CI −0.38 to 0.12; permutation $P = 0.29$). Because the sample-level pattern was not reproducible in two independent cohorts, it is reported here as exploratory and is not used as primary evidence. We did not pursue further normalization or activity-stratified specifications after this third non-replication, because additional analyses would risk specification searching. The gene-level, single-cell and tissue-concentration analyses in the main text do not depend on it. GSE162694 F0–F1 includes 31 normal liver biopsies with NAS=0, whereas the early groups in GSE130970 and GSE135251 are NAFLD only; this difference in control definition may explain part of the discrepancy, but not all of it, because the NAFLD-only F0–F1 subgroup of GSE162694 remained lower ($\rho \approx -0.27$). Across all three cohorts and both stage strata, ACTA2 correlated more strongly with MYH11 than with COL1A1 (six of six comparisons), consistent with a mural-weighted readout, although the magnitude and stage dependence of that difference were not consistent.

#### Supplementary Note 4. Spatial validation

CosMx (pre-registered). A spatial addendum was registered on OSF before data access (doi 10.17605/OSF.IO/27MVH; ref 61), specifying the stage labels, the mural (MYH11, TAGLN, RGS5, PDGFRB) and collagen (COL1A1, COL1A2, COL3A1, DCN, LUM) cell-level scores with ACTA2 excluded, early ($n = 4$) versus advanced ($n = 7$) contrasts, and decision rules (supported: 95% CI excluding 0 in the expected direction; suggestive: direction-consistent with the CI crossing 0; not supported: opposite direction). H1 — a stage-dependent shift of $\rho$(ACTA2, mural) − $\rho$(ACTA2, collagen) — was suggestive (+0.026; stratified permutation $P = 0.13$; section-level bootstrap 95% CI crossing zero), depended on the left-to-right label assignment (approximately zero under the alternative ordering) and on one slide (−0.006 without Leuven2). H2 (cell geography) showed ACTA2+ cells closer to endothelial cells than to COL1A1-high regions in 10 of 11 sections (descriptive sign test $P = 0.012$; sections within slides are not independent), but the pre-specified early–advanced narrowing was not supported (+1.4 µm; $P = 0.78$), and the distance metric itself is confounded by reference abundance and lattice discretisation. H3 (a falling mural-like share of ACTA2) was opposite in direction at every threshold, and the burden-based variant H5 opposed the dilution form as well — both not supported. H4 (dose) was suggestive: ACTA2 in collagen-like cells rose with stage (early − advanced −0.15; $P = 0.14$; Spearman versus stage rank +0.69), while mural-like ACTA2 rose slightly rather than remaining flat (−0.13; $P = 0.72$). No pre-registered hypothesis met the 'supported' criterion.

CosMx (independent re-analysis). We analysed the CosMx atlas GSE312698 (57; eleven staged human liver sections from four slides: 1 normal, 2 MASL, 1 F1, 4 F3, 1 F4 and 2 end-stage explants; stages taken from the deposited sample description) with an independent design: FOV-based section segmentation (single-linkage, 1.2–1.8 mm), cell-level mural (MYH11, TAGLN, RGS5, ACTG2, PDGFRB; CNN1 and MYOCD are absent from the panel) and collagen (COL1A1, COL1A2, COL3A1, DCN, LUM) scores with ACTA2 excluded, and exact permutation tests (C11,4 = 330) for early ($n = 4$: normal, MASL, F1) versus advanced ($n = 7$: F3, F4, explant) comparisons. At the section level, pseudo-bulk expression with true CPM (denominator = all panel transcripts) failed to discriminate early from advanced sections for every marker (ACTA2 AUC 0.46, COL1A1 0.50, collagen score 0.50; all exact $P > 0.8$); an earlier panel-share normalisation gave inflated values (ACTA2 0.61, COL1A1 0.75) and is not used. Decomposition showed that the stage increase in ACTA2 was driven by a higher fraction of ACTA2-positive cells (Spearman $\rho = +0.62$) rather than by per-cell intensity (early − advanced difference −0.003; $P = 0.89$); for COL1A1 both components rose. In per-cell regression with slide fixed effects and a scar-compartment indicator (25,528 ACTA2+ cells), the stage coefficient for ACTA2 was −0.004 ($P = 0.03$) — no per-cell upregulation — whereas for COL1A1+ cells it was +0.0065 ($P = 0.001$). ACTA2+ cells were closer to vessels than to scar regions in 69–77% of sections at all stages, and per-cell ACTA2 was indistinguishable between vessel- and scar-proximal cells (0.748 vs 0.753). The mural score rose only weakly and non-significantly with stage (AUC 0.68, exact $P = 0.48$; at most a weak positive trend), so strict stage-invariance of the mural compartment cannot be assumed. This independent re-analysis complements the pre-registered analysis described above; its results are post hoc.

Visium (independent re-analysis). We analysed 33 staged Visium biopsies from ten capture areas of the MASLD-spectrum cohort of Vu et al. (59; UQeSpace 10.48610/e95155f). Per-biopsy stages — early F0–F1 ($n = 14$), intermediate F2–F3a ($n = 5$), late F3b–F4 ($n = 14$) — were read from the study's Fig. 1B and assigned to spatially segmented biopsy cores (33 of 33); two capture areas not shown in Fig. 1B were excluded. Late-versus-early discrimination was high for ACTA2 (AUC 0.81, cluster-bootstrap 95% CI 0.62–0.96), COL1A1 (0.89), COL3A1 (0.89) and the collagen score (0.94); the ordinal trend was significant for ACTA2 (Jonckheere–Terpstra $P = 0.005$) and for the matrix markers ($P < 0.001$). However, the single-marker COL1A1 advantage over ACTA2 was not established (ΔAUC +0.08, 95% CI −0.14 to +0.35, stratified permutation $P = 0.46$), and the collagen-score advantage was borderline (ΔAUC +0.13, 95% CI −0.03 to +0.33, $P = 0.068$). In the early contrast (F0–F1 versus F2–F3a), ACTA2 did not discriminate (AUC 0.63, $P = 0.50$) and neither did COL1A1 alone (AUC 0.59, $P = 0.58$), whereas the five-gene collagen score did (AUC 0.77, $P = 0.027$). Spot-level decomposition again showed a prevalence-driven ACTA2 increase ($\rho = +0.64$; $P < 0.001$) without a significant per-spot intensity change ($\rho = +0.24$; $P = 0.18$), versus a strong intensity component for COL1A1 ($\rho = +0.74$; $P < 0.001$; positive-spot intensity 0.89 to 1.30 from early to late). ΔAUCs were stable after adjustment for spot number and total UMI. Biopsy-level ΔAUCs were not significant, but sensitivity analyses recovered the magnitude of the bulk meta-analysis: adjusting for hepatocyte-content proxies (ALB, APOA1, KRT8, KRT18) together with tissue size and sequencing depth raised the COL1A1-minus-ACTA2 ΔAUC from +0.08 to +0.19 (95% CI +0.01 to +0.43) and the collagen-score advantage to +0.21; spot-level units (11,578 spots, biopsy-clustered bootstrap) gave ΔAUCs of +0.11 (95% CI +0.05 to +0.16) for COL1A1 and +0.19 (+0.13 to +0.25) for the collagen score, with spot-level AUCs of 0.57 (ACTA2), 0.68 (COL1A1) and 0.76 (collagen score); and excluding the smallest biopsies left the estimates unchanged (+0.09 and +0.14). These analyses are post hoc and composition-dependent, but they indicate that the biopsy-level null reflects power and composition noise rather than a null effect.

Resolution. At native 55 µm Visium spots, ACTA2 co-varied more with the collagen than with the mural score (mural side higher in 10 of 33 biopsies; sign test $P = 0.035$). When spots were aggregated to 400 and 800 µm pseudo-spots, the difference reverted towards the mural side (mean $\Delta\rho$ −0.02 at 55 µm, +0.02 at 400 µm and +0.07 at 800 µm; 13 of 19 biopsies mural-side at 800 µm, paired sign test $P = 0.019$), and at single-cell CosMx resolution ACTA2 was mural-associated (9 of 11 sections). However, aggregating CosMx cells to 55 µm pseudo-spots attenuated but did not reverse the mural association (mean $\Delta\rho$ +0.014 at single-cell versus +0.003 at 55 µm; 7 of 11 sections), so at the same nominal scale the two platforms differ. The resolution dependence is therefore supported within the Visium cohort, but cross-platform differences cannot be attributed to resolution alone.

Summary. Across the two platforms the mechanism-level findings were consistent: expansion of the ACTA2-positive compartment without per-cell upregulation, mirrored by genuine per-cell rises in COL1A1, and early-stage ACTA2 near-random. Discrimination differences were not significant in either cohort ($n = 11$ sections; $n = 33$ biopsies); in the Visium cohort ACTA2 rose with stage and the matrix signature separated early-stage biopsies, but the single-marker COL1A1 advantage was not established. The mural compartment rose only weakly and non-significantly in both cohorts, and within Visium the association of ACTA2 shifted from matrix-side at spot resolution to mural-side at 400–800 µm. Composition-adjusted and spot-level sensitivities recovered the bulk-meta ΔAUC magnitude (+0.11 to +0.21, post hoc), indicating that the biopsy-level null reflects power and composition noise. These analyses are exploratory and refine, rather than overturn, the bulk conclusions.


### Supplementary Figures

**Supplementary Figure S1.** Within-cohort genome-wide ranking of ACTA2 and matrix markers. Each cell is the percentile of a marker within its own cohort; percentiles are not compared across cohorts. GSE162694 is shown on its deposited scale (ACTA2 46.9th percentile); the library-corrected re-analysis used for Table 2 gives 55.6th.

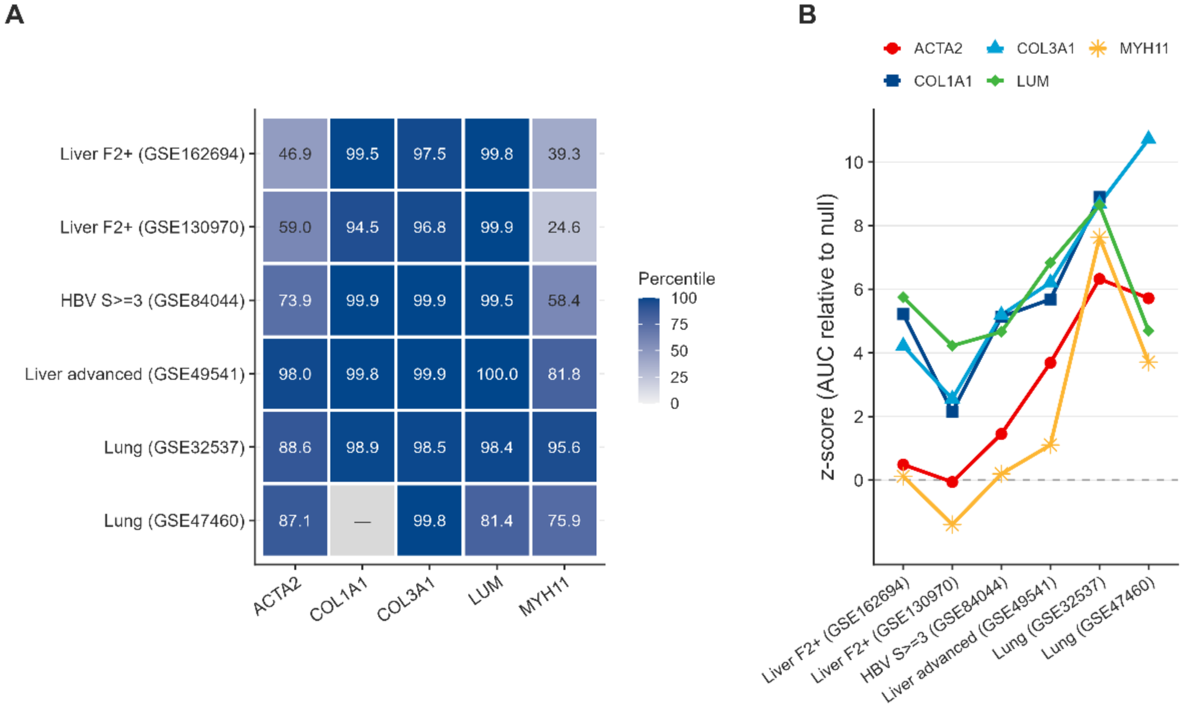

**Supplementary Figure S2.** Kidney deconvolution of the diabetic-nephropathy single-cell reference. (A) Estimated cell-type proportions and (B) each cell type's share of total ACTA2 expression. Fibroblasts and myofibroblasts account for 2.4% of cells but 56.2% of ACTA2 expression, whereas proximal tubules account for 75.6% of cells but 27.9% of ACTA2.

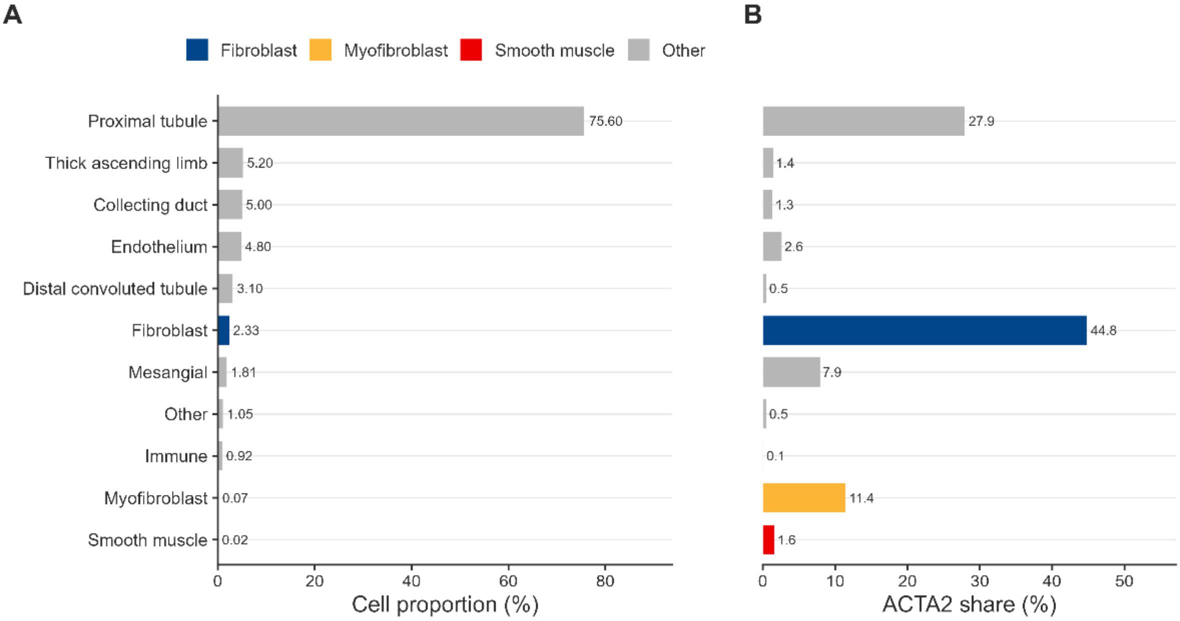

**Supplementary Figure S3.** External validation in the HBV liver cohort (GSE84044). Each point is a gene plotted by its compartment-loading difference (myofibroblast minus mural) against its within-cohort AUC percentile for significant fibrosis ($S \geq 2$); the grey line joins the median of each loading bin. Across 21,358 genes the loading difference and the percentile were correlated (Spearman $\rho = 0.85$; $\rho = 0.94$ for myofibroblast loading alone, as in Figure 5). ACTA2 has a negative loading difference (−0.11) yet sits at the 86.3rd percentile, whereas COL1A1 (0.95) and LUM (0.82) sit at the top right (99.8th percentile for both).

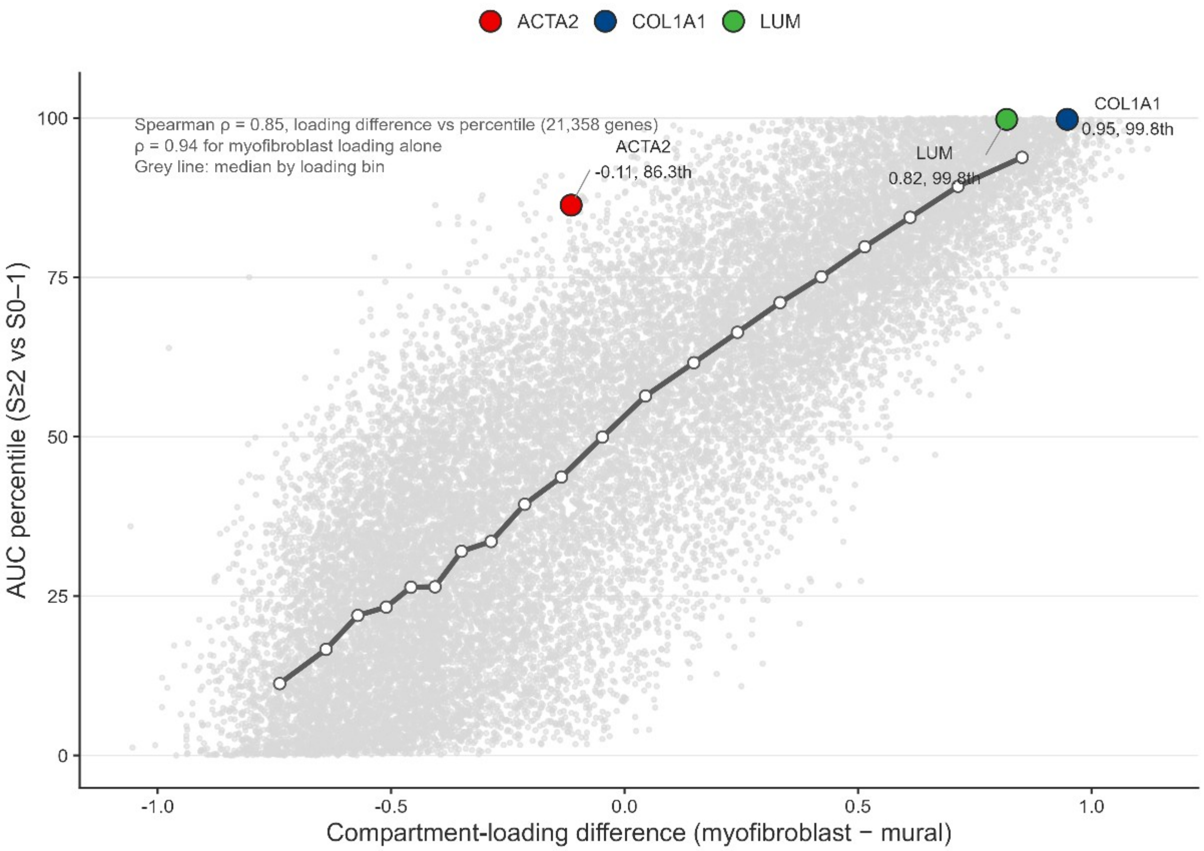

**Supplementary Figure S4.** Non-liver validation. Each panel shows every gene in a lung or heart cohort (grey points), the median disease-versus-control AUC percentile of each myofibroblast-loading decile (blue line, interquartile band) and the position of ACTA2, COL1A1 and LUM. Decile medians span only the central range of the loading distribution; COL1A1 and LUM lie in its upper tail (loading 0.6–0.7), beyond the outermost decile, and sit on the extension of the same trend. $\rho$ is the gene-level Spearman correlation between loading and percentile. ACTA2 lies at or above the loading-implied curve in all four cohorts.

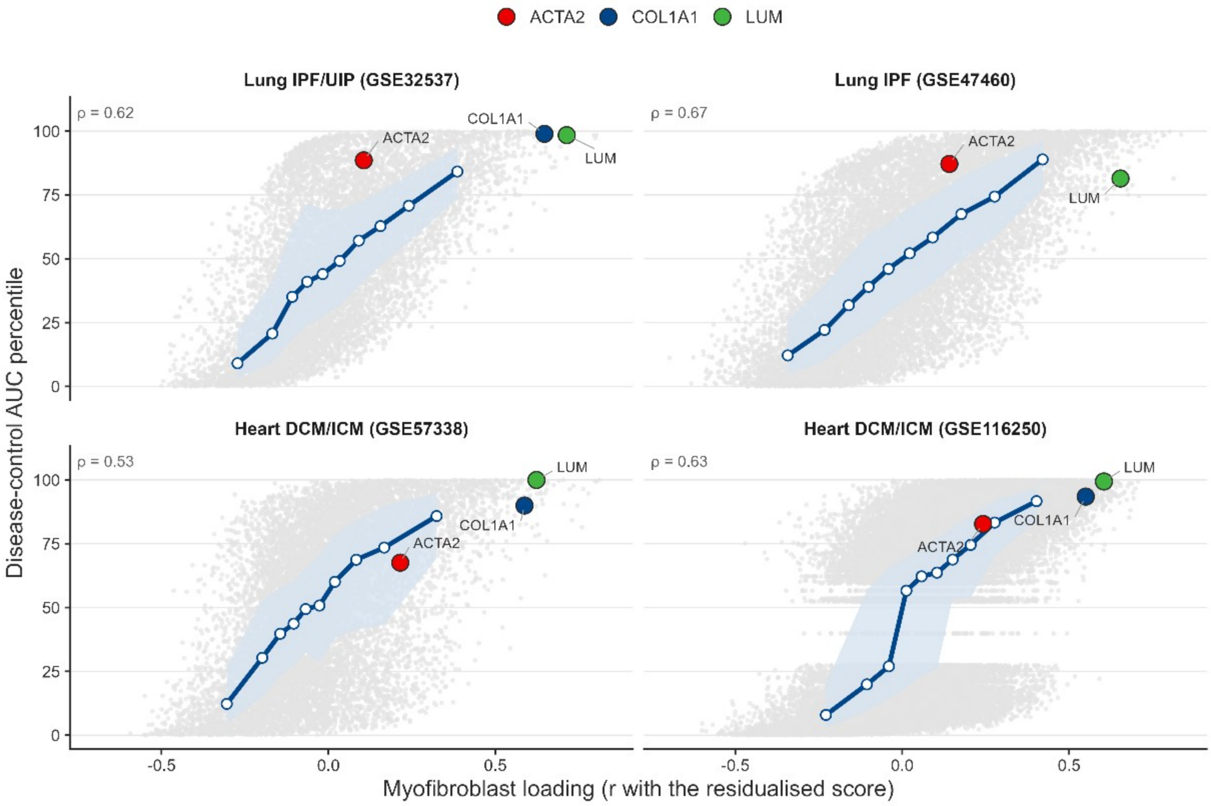

**Supplementary Figure S5.** Paired marker change in two biopsy series. (A) GSE106737, 21 pairs, all with histological improvement. (B) GSE83452, 20 patients with NASH resolution and 17 with persistent NASH. Thin lines join each person's ACTA2 and COL1A1 changes; thick bars are medians with 95% bootstrap CIs (2,000 resamples). No marker changed significantly after Benjamini–Hochberg correction in either series.

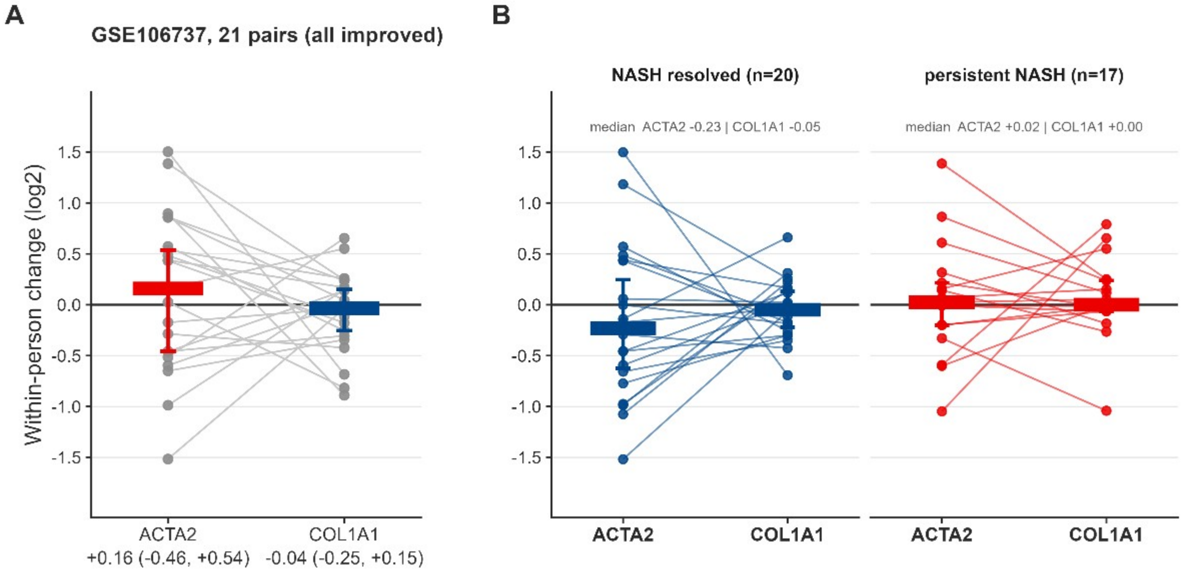


**Supplementary Figure S6.** Exploratory sample-level co-expression. Stage-stratified Spearman correlations between bulk ACTA2 and MYH11 or COL1A1 in GSE162694 (left), GSE130970 (middle) and GSE135251 (right). $\rho$ is shown beside each point (MYH11 left, COL1A1 right), the number of samples (n) at the bottom of each panel, and bars are 95% CIs (Fisher z). The GSE162694 pattern did not replicate in the two independent cohorts; the analysis is exploratory and is not used as primary evidence.

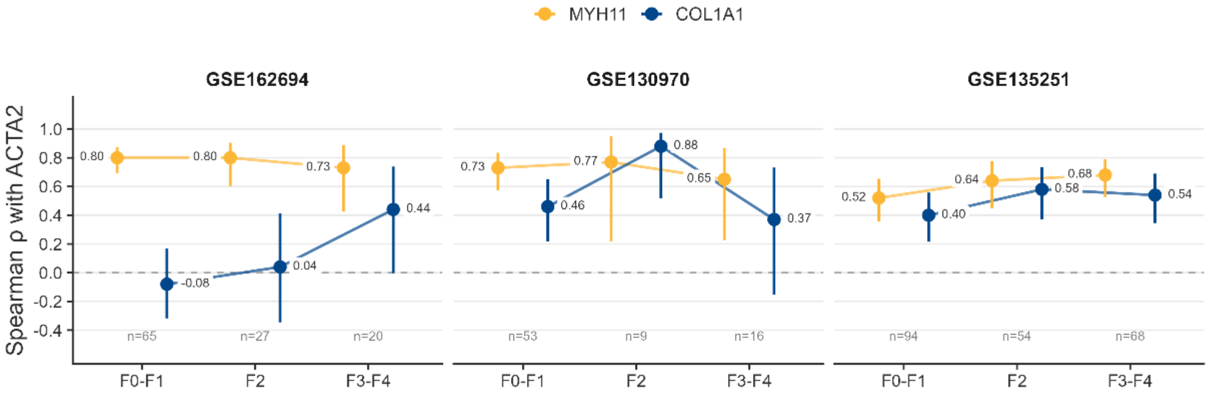

**Supplementary Figure S7.** Two-compartment generative model versus observed stage AUCs. The model is built from measured per-cell parameters (mural share of ACTA2, per-cell myofibroblast induction) with a constant mural baseline; the shaded band is its simulation range. It reproduces the flat-early, late-jump shape (F2/F3/F4 0.51, 0.53, 0.94) but not the observed F2 dip (0.355), which requires the mural fall of Figure 6C.

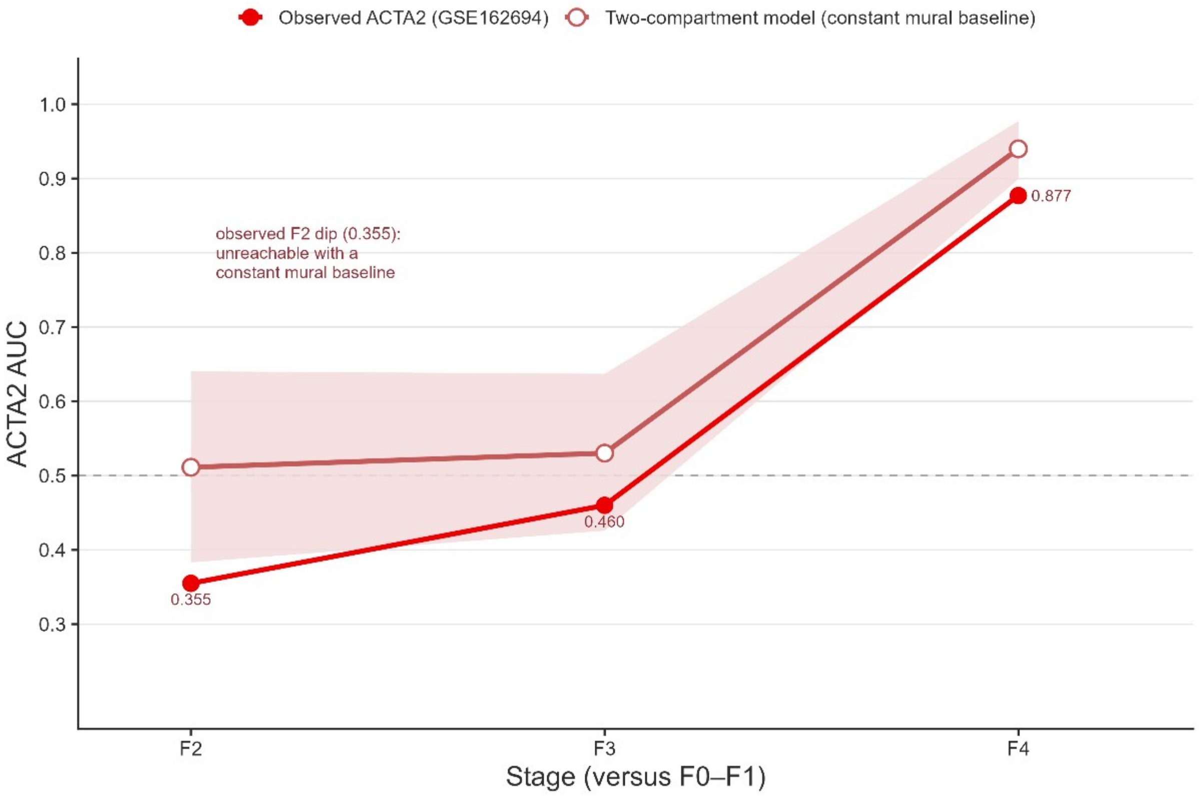

**Supplementary Figure S8.** Cohort identification and disposition. Identification: a GEO database search (3,152 records; liver 903, lung 650, kidney 975, heart 624) plus 20 records snowballed from review reference lists and GEO cohort records. Title-level screening of the 3,152 search-arm records excluded 2,896 (1,547 not bulk tissue transcriptomes, 1,023 with fewer than 50 samples, 115 with no fibrosis contrast, 211 duplicate or otherwise non-eligible), leaving 256 search-arm records; with the 20 snowballed records, 276 records were assessed. The ten discovery cohorts of Table 1 (all snowballed) meet the Methods 2.1 criteria; five cohorts identified after registration were examined separately (Table S5); five pre-registered replication cohorts are in Table S10. Orthogonal platforms: spatial (CosMx, 11 sections; Visium, 33 biopsies; 52 human-liver spatial series screened, of which two GeoMx series were newly checked and excluded — GSE255312 lacks stage annotation, GSE287826 captures CK8/18+ hepatocytes only), staged proteome (72 biopsies), GTEx (n = 226). Documented exclusions: GSE49541 restricted to F3–F4; GSE57338 lacks six matrix transcripts; GSE202379 single-nucleus; mouse GSE237384 has no sham arm.

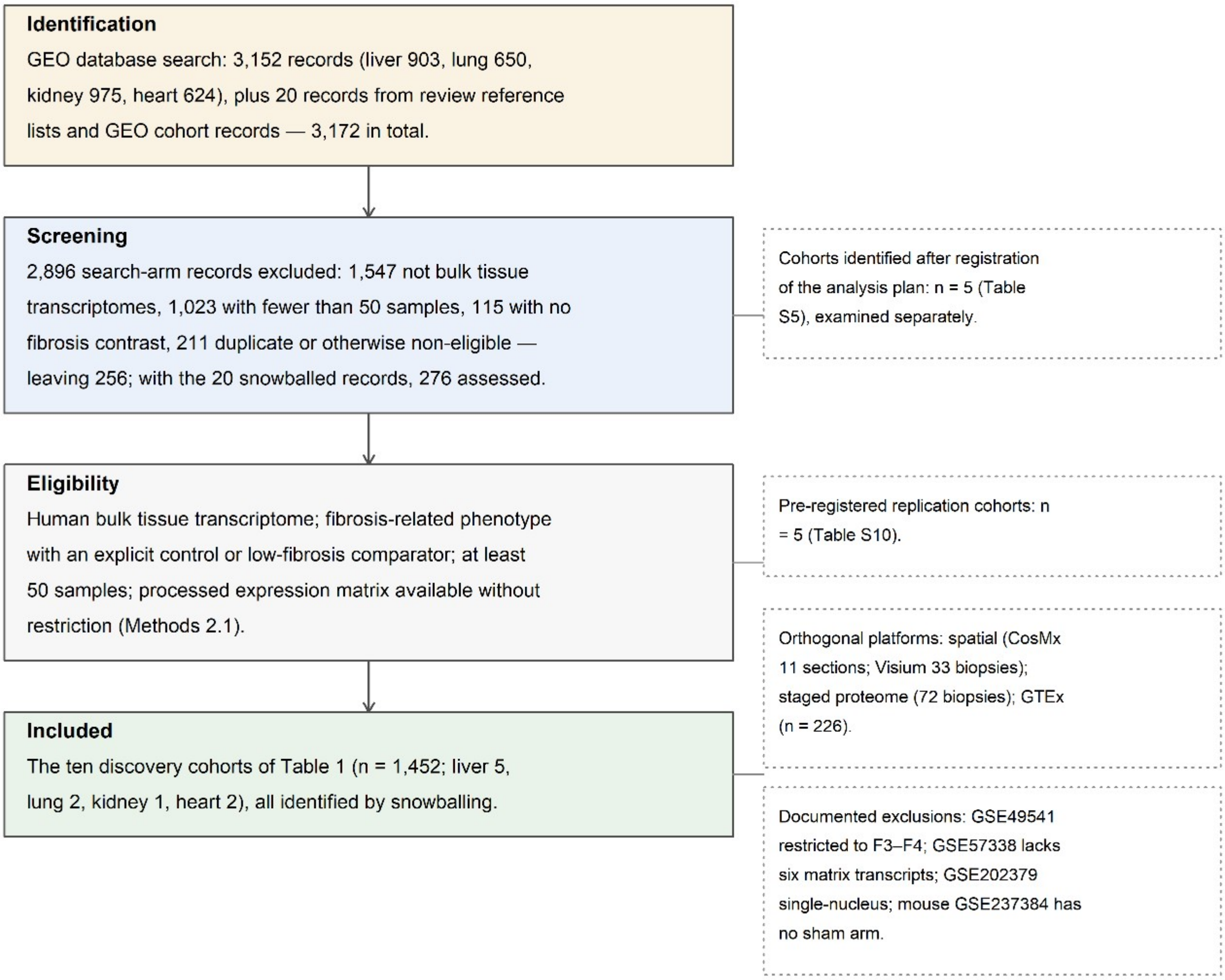

### Supplementary Tables

#### Supplementary Table S1.

Genome-wide distribution of marker discrimination within each cohort: median AUC, interquartile range and the percentage of genes below 0.5.

| Cohort | Median AUC | IQR | Genes below AUC 0.5 (%) |
| --- | --- | --- | --- |
| GSE162694 | 0.532 | 0.128 | 36.7 |
| GSE130970 | 0.474 | 0.136 | 60.2 |
| GSE84044 | 0.479 | 0.197 | 55.4 |
| GSE49541 | 0.500 | 0.097 | 48.9 |
| GSE32537 | 0.512 | 0.346 | 48.1 |
| GSE47460 | 0.496 | 0.274 | 50.8 |

AUC = area under the receiver-operating characteristic curve for the disease or fibrosis contrast defined for each cohort (Table 1); IQR = interquartile range of per-gene AUCs. The final column gives the percentage of all genes quantified in that cohort with an AUC below 0.5.

#### Supplementary Table S2.

Kidney deconvolution of the diabetic-nephropathy single-cell reference: cell-type proportions and each cell type's share of total ACTA2 expression.

| Cell type | Proportion of cells (%) | Share of ACTA2 transcripts (%) |
| --- | --- | --- |
| Proximal tubule | 75.6 | 27.9 |
| Thick ascending limb | 5.2 | 1.4 |
| Collecting duct | 5.0 | 1.3 |
| Endothelium | 4.8 | 2.6 |
| Distal convoluted tubule | 3.1 | 0.5 |
| Fibroblast | 2.33 | 44.8 |
| Mesangial | 1.81 | 7.9 |
| Other | 1.05 | 0.5 |
| Immune | 0.92 | 0.1 |
| Myofibroblast | 0.07 | 11.4 |
| Smooth muscle | 0.02 | 1.6 |

Proportions are shares of all cells in the single-cell reference; the ACTA2 column gives each cell type's share of total ACTA2 transcripts. Percentages may not sum to 100 because of rounding.

### Supplementary Table S3.

Sensitivity of the HBV cohort comparison (GSE84044) to batch exclusion and normalisation.

| Analysis | Result |
| --- | --- |
| HBV full cohort | ACTA2 0.590; COL1A1 0.820 |
| HBV excluding batches 2/4 (n=112) | ACTA2 0.593; COL1A1 0.885 |
| HBV batch-corrected (n=124) | ACTA2 0.581; COL1A1 0.802 |
| Kidney PC2/4/5 adjusted | ACTA2 0.55-0.58; COL1A1 0.77-0.79; P=0.0006-0.0068 |
| Ribosomal/mitochondrial exclusion | max percentile change 0.3 points |
| GSE162694 F4 vs F0-F3 depth | 34.1M vs 21.5-25.8M reads; effect persists after downsampling |
| F3-F4 decomposition | slope 0.58 (0.50-0.64); excess 35% (slope 1) or 63% (estimated slope) |

ΔAUC = AUC(COL1A1) − AUC(ACTA2); positive values indicate better discrimination by COL1A1. Each row re-runs the primary comparison under the stated batch handling or normalisation; CIs and P values follow Methods 2.3.

#### Supplementary Table S4.

Detection rates and mean log-normalised expression of matrix and mural markers across the mesenchymal clusters of the liver reference (GSE136103): Mesenchyme 1, Mesenchyme 2 and myofibroblasts.

| Marker | Mesenchyme 1 det | Mesenchyme 2 det | Myofibroblast det | Mesenchyme 1 mean | Mesenchyme 2 mean | Myofibroblast mean |
| --- | --- | --- | --- | --- | --- | --- |
| COL1A1 | 0.138 | 0.364 | 0.912 | - | - | - |
| DCN | 0.243 | 0.695 | 0.997 | - | - | - |
| PDGFRB | 0.619 | 0.727 | 0.478 | - | - | - |
| ACTA2 | 0.985 | 0.960 | 0.758 | 4.07 | 3.63 | 1.55 |
| CNN1 | 0.522 | 0.343 | 0.101 | - | - | - |
| MYOCD | 0.188 | 0.142 | 0.006 | - | - | - |
| MYH11 | - | - | - | 2.70 | 1.62 | 0.06 |
| PECAM1 | 0.015 | 0.036 | 0.082 | - | - | - |
| PTPRC | 0.032 | 0.036 | 0.063 | - | - | - |

“det” = percentage of cells in that cluster with at least one detected transcript; “mean” = mean log-normalised expression across all cells of the cluster. Cluster labels follow the deposited annotation of GSE136103.

#### Supplementary Table S5.

Independent external cohorts not used in the discovery analysis.

| Cohort | Organ | Contrast | n | Cases | AUC ACTA2 | AUC COL1A1 | ΔAUC |
|---|---|---|---|---|---|---|---|
| GSE163211 | Liver | Fibrosis F1–F4 vs none | 318 | 82 | 0.610 | 0.719 | +0.109 |
| GSE48452 | Liver | Fibrosis ≥1 vs 0 | 71 | 24 | 0.621 | 0.770 | +0.149 |
| GSE33814 | Liver | Steatohepatitis vs normal | 25 | 12 | 0.788 | 0.865 | +0.077 |
| GSE28619 | Liver | Alcoholic hepatitis vs control | 22 | 15 | 0.810 | 1.000 | +0.190 |
| GSE14323 | Liver | Cirrhosis vs normal | 60 | 41 | 0.928 | 0.967 | +0.039 |

*ΔAUC = AUC(COL1A1) − AUC(ACTA2); positive indicates COL1A1 better. These cohorts were identified after the analysis plan was registered and were not used in any discovery analysis. GSE163211 and GSE48452 use graded fibrosis contrasts; the remaining three are disease- or end-stage-versus-normal contrasts, in which both markers approach ceiling and ΔAUC is compressed. GSE14323 restricted to cirrhosis and normal samples; HCC and cirrhosis-HCC samples excluded. The pre-specified failure criterion (≥2 cohorts with negative ΔAUC) was not met.*

#### Supplementary Table S6.

Compartment loading of ACTA2 and reliability of the mural signature.

| Cohort | Organ | n | Δ loading | α (mural) | α (myo) | Reliable |
| --- | --- | --- | --- | --- | --- | --- |
| GSE47460 | Lung | 429 | −0.711 | 0.89 | 0.77 | Yes |
| GSE32537 | Lung | 217 | −0.679 | 0.92 | 0.89 | Yes |
| GSE162694 | Liver | 143 | −0.757 | 0.83 | 0.89 | Yes |
| GSE130970 | Liver | 78 | −0.406 | 0.80 | 0.95 | Yes |
| GSE14323 | Liver (cirrhosis) | 58 | −0.401 | 0.67 | 0.85 | Yes |
| GSE104954 | Kidney | 60 | −0.352 | 0.65 | 0.94 | Yes |
| GSE84044 | Liver | 124 | −0.184 | 0.64 | 0.94 | Yes |
| GSE57338 | Heart | 313 | −0.137 | 0.39 | 0.85 | No |
| GSE116250 | Heart | 64 | −0.020 | 0.34 | 0.93 | No |
| GSE49541 | Liver (F3–F4) | 72 | +0.100 | 0.14 | 0.89 | No |
| GSE28619 | Liver (alcohol) | 22 | +0.221 | 0.19 | 0.96 | No |

*Δ loading = r(myofibroblast) − r(mural) after mutual residualisation of the two compartment scores; negative values indicate ACTA2 loads more on the mural axis. α is Cronbach's α of the four-gene mural signature (MYH11, CNN1, MYOCD, TAGLN) and the five-gene myofibroblast signature (COL1A1, COL1A2, COL3A1, DCN, LUM) within each cohort. Δ loading was strongly related to mural-signature reliability (Spearman $\rho = -0.96$ across the eleven cohorts): it was negative in all seven cohorts with $\alpha \geq 0.6$ (median −0.41) and scattered around zero where $\alpha < 0.6$. GSE49541 is excluded from interpretation because its deposited matrix collapses low-abundance transcripts (all seven MYH11 probes at the detection floor, $\alpha = 0.14$); reprocessing from raw CEL restored the MYH11 scale (4.95, versus 4.98 in GSE84044) but not the between-sample variance. GSE14323 is the only end-stage cohort with a reliable signature and shows ACTA2 remaining mural-loaded in cirrhosis. Note: the mural-signature genes were mapped to their canonical Ensembl identifiers (MYOCD ENSG00000141052); using the correct identifier raises GSE162694 α from 0.53 to 0.83 and moves its Δ loading from −0.626 to −0.757.*

#### Supplementary Table S7.

Attribution of ACTA2 variance to the mural and myofibroblast scores.

| Cohort | n | $R^2$ mural | $R^2$ myofibroblast | $R^2$ joint | Unique mural | Unique myofibroblast |
| --- | --- | --- | --- | --- | --- | --- |
| GSE130970 | 78 | 0.79 | 0.39 | 0.88 | 0.49 | 0.08 |
| GSE32537 | 217 | 0.85 | 0.26 | 0.86 | 0.61 | 0.01 |
| GSE47460 | 429 | 0.82 | 0.14 | 0.83 | 0.70 | 0.02 |
| GSE14323 | 115 | 0.61 | 0.59 | 0.72 | 0.12 | 0.11 |
| GSE162694 | 143 | 0.70 | 0.12 | 0.70 | 0.58 | 0.00 |
| GSE84044 | 124 | 0.40 | 0.27 | 0.55 | 0.28 | 0.16 |

*Within GSE162694, by fibrosis stage*

| Stage | n | $R^2$ mural | $R^2$ myofibroblast | $R^2$ joint |
| --- | --- | --- | --- | --- |
| F0–F1 | 96 | 0.75 | 0.04 | 0.76 |
| F2 | 27 | 0.49 | 0.11 | 0.49 |
| F3 | 8 | 0.38 | 0.36 | 0.52 |
| F4 | 12 | 0.67 | 0.58 | 0.81 |

*ACTA2 was regressed on the mural and myofibroblast scores after z-standardisation within each cohort; $R^2$ values are the variance explained by each score alone and by both jointly, and unique contributions are the increment over the other score. The myofibroblast contribution rises monotonically with stage in GSE162694 (0.04, 0.11, 0.36, 0.58 for F0–F1, F2, F3 and F4) while the mural contribution falls from 0.75 in F0–F1 to 0.38 in F3. Stage-stratified estimates rest on 8 and 12 samples for F3 and F4 and are correspondingly imprecise.*

#### Supplementary Table S8.

Protein-level discrimination in a staged MASLD liver proteome (MSV000094959; 72 biopsies: 7 controls, 17 MASL, 38 MASH without advanced fibrosis [F0–2], 10 MASH with advanced fibrosis [F3–4]).

| Protein | MASH F0–2 vs Control | MASH F3–4 vs Control | MASH F3–4 vs F0–2 | MASL vs Control |
| --- | --- | --- | --- | --- |
| ACTA2 (α-SMA) | 0.357 (0.211–0.530) | 0.829 (0.571–1.000) | 0.832 (0.703–0.937) | 0.630 (0.395–0.840) |
| COL1A1 | 0.553 (0.320–0.782) | 0.757 (0.486–0.971) | 0.734 (0.537–0.903) | 0.689 (0.437–0.908) |
| COL1A2 | 0.447 (0.248–0.662) | 0.686 (0.414–0.929) | 0.689 (0.458–0.895) | 0.681 (0.454–0.899) |
| COL3A1 | 0.485 (0.267–0.699) | 0.786 (0.543–0.971) | 0.803 (0.632–0.937) | 0.647 (0.420–0.849) |
| MYH11 | 0.398 (0.233–0.590) | 0.829 (0.586–1.000) | 0.766 (0.589–0.918) | 0.798 (0.613–0.950) |
| TAGLN | 0.361 (0.211–0.526) | 0.886 (0.686–1.000) | 0.866 (0.745–0.963) | 0.538 (0.311–0.748) |

*Values are AUC (95% CI from 2,000 paired bootstrap resamples) for distinguishing the named groups, computed on Spectronaut protein quantities normalised to ACTG1 (actin cytoplasmic 1), which was stable across groups (median 2.63–3.19 $\times 10^6$). Normalisation sensitivity (full-proteome per-sample median; ALB): early ACTA2 0.496 and 0.353 versus 0.357 under ACTG1, late ACTA2 0.871 and 0.714 versus 0.829; COL1A1 exceeded ACTA2 at the early end and α-SMA remained at or above COL1A1 at the advanced end under every normaliser. Group definitions are those of the original study. α-SMA (ACTA2) fell below the null for the early contrast (MASH F0–2 versus control, AUC 0.357) and, together with the mural markers MYH11 and TAGLN, rose sharply for advanced fibrosis (F3–4), reproducing the transcript-level stage dependence; COL1A1 exceeded α-SMA only at the early end. Median normalised abundances by group: ACTA2 454 (control), 490 (MASL), 324 (F0–2), 633 (F3–4); MYH11 166, 212, 138, 230; COL1A1 10.7, 51.6, 12.5, 73.3 ($\times 10^{-3}$). The early α-SMA interval (0.211–0.530) crosses chance, so the early result is a point estimate below 0.5 rather than evidence below the null.*

#### Supplementary Table S9.

Stage-resolved compartmental direction at F2 versus F0–F1: per-gene AUC in the discovery cohort and the pre-registered confirmatory cohort (OSF 10.17605/OSF.IO/CKESX).

| Category | Gene | GSE162694 AUC | GSE130970 AUC |
| --- | --- | --- | --- |
| Mural | MYH11 | 0.430 | 0.430 |
| Mural | CNN1 | 0.497 | 0.510 |
| Mural | TAGLN | 0.496 | 0.500 |
| Mural | MYOCD | 0.485 | 0.410 |
| Mural | ACTA2 | 0.355 | 0.420 |
| Mural | DES | 0.360 | 0.410 |
| Mural | ACTG2 | 0.410 | 0.460 |
| Matrix | COL1A1 | 0.686 | 0.570 |
| Matrix | COL1A2 | 0.726 | 0.570 |
| Matrix | COL3A1 | 0.647 | 0.640 |
| Matrix | DCN | 0.662 | 0.600 |
| Matrix | LUM | 0.740 | 0.630 |
| Matrix | FN1 | 0.443 | 0.400 |
| Matrix | TIMP1 | 0.649 | 0.700 |
| Matrix | POSTN | 0.443 | 0.480 |
| Hepatocyte | ALB | 0.291 | 0.430 |
| Hepatocyte | APOA1 | 0.436 | 0.590 |
| Hepatocyte | APOB | 0.350 | 0.400 |
| Hepatocyte | APOC3 | 0.389 | 0.400 |
| Hepatocyte | TTR | 0.307 | 0.310 |
| Hepatocyte | SERPINA1 | 0.323 | 0.620 |
| Hepatocyte | FABP1 | 0.340 | 0.320 |
| Hepatocyte | AHSG | 0.275 | 0.440 |
| Hepatocyte | HP | 0.390 | 0.430 |
| Hepatocyte | FGG | 0.370 | 0.580 |

*Category medians: GSE162694 mural 0.430, matrix 0.655, hepatocyte 0.345; GSE130970 mural 0.430, matrix 0.582, hepatocyte 0.427. The GSE130970 analysis was specified before execution in the OSF registration (categories, Entrez identifiers, contrasts, success criteria: H1 mural median below 0.5; H2 matrix median above 0.5; H3 hepatocyte median below 0.5, reported regardless). All three hypotheses held in the primary analysis (F2, $n = 9$, versus F0–F1, $n = 53$) and in the pre-specified sensitivity analysis (F2+F3 pooled, $n = 23$, versus F0–F1: mural 0.445, matrix 0.652, hepatocyte 0.468). ACTA2's own F2 AUC (0.423) had been reported before registration (Figure 6A) and is not part of the registration's category-level test. In GSE162694, excluding the 31 histologically normal controls changed the mural median from 0.430 to 0.423 and ACTA2 from 0.355 to 0.342, so the control definition does not drive the F2 dip.*

### Supplementary Table S10.

Pre-registered five-cohort confirmation (four primary cohorts with an F2 stratum plus one advanced-contrast cohort; OSF 10.17605/OSF.IO/U3DKJ): category medians at F2 versus F0–F1 and the registered criteria.

| Cohort | Contrast | n (case/ctrl) | Mural | H1 | Matrix | H2 | Hepatocyte | H3 | Mural* |
|---|---|---|---|---|---|---|---|---|---|
| GSE174478 | F2 vs F0–F1 | 23 / 36 | 0.525 | No | 0.617 | Yes | 0.572 | No | 0.519 |
| GSE240729 | F2 vs F0–F1 | 25 / 26 | 0.609 | No | 0.650 | Yes | 0.418 | Yes | 0.609 |
| GSE281797 | F2 vs F0–F1 | 20 / 68 | 0.397 | Yes | 0.552 | Yes | 0.457 | Yes | 0.397 |
| GSE225740 | F2 vs F0–F1 | 15 / 53 | 0.552 | No | 0.701 | Yes | 0.503 | No | 0.552 |

*Pre-specified sensitivity: F2+F3 pooled versus F0–F1*

| Cohort | n (case/ctrl) | Mural | H1 | Matrix | H2 | Hepatocyte | H3 |
|---|---|---|---|---|---|---|---|
| GSE174478 | 47 / 36 | 0.613 | No | 0.702 | Yes | 0.608 | No |
| GSE240729 | 35 / 26 | 0.604 | No | 0.685 | Yes | 0.391 | Yes |
| GSE281797 | 26 / 68 | 0.373 | Yes | 0.588 | Yes | 0.407 | Yes |
| GSE225740 | 28 / 53 | 0.586 | No | 0.688 | Yes | 0.518 | No |

Advanced contrast (H4: mural median above 0.5 for F3–F4 versus F0–2): GSE174478 0.660, GSE240729 0.626, GSE281797 0.354, GSE225740 0.676, GSE276114 0.794 (the fifth registered cohort, which has no F2 stratum); met in 4 of 5 cohorts.

| Cohort | n (case/ctrl) | Mural | H4 | Matrix | Hepatocyte |
|---|---|---|---|---|---|
| GSE174478 | 35 / 59 | 0.660 | Yes | 0.685 | 0.591 |
| GSE240729 | 16 / 51 | 0.626 | Yes | 0.818 | 0.355 |
| GSE281797 | 6 / 88 | 0.354 | No | 0.693 | 0.248 |
| GSE225740 | 19 / 68 | 0.676 | Yes | 0.702 | 0.503 |
| GSE276114 | 138 / 39 | 0.794 | Yes | 0.638 | 0.444 |

*Values are median per-gene AUC (Mann-Whitney) across the genes of each category, computed on log2(CPM+1) from raw counts as deposited. H1: mural median below 0.5; H2: matrix median above 0.5; H3: hepatocyte median below 0.5. The registered global criterion (H1 and H2 in at least three of the four primary cohorts) was not met: H2 held in 4 of 4, H1 in 1 of 4, H3 in 2 of 4. The pre-specified sensitivity reproduced the dissociation (H2 4/4, H1 1/4). Across the four primary cohorts the depth of the mural deficit did not follow the strength of matrix expansion (weakest matrix signal 0.552 with the deepest deficit 0.397; strongest 0.701 with 0.552). Three deviations were recorded before hypotheses were evaluated: sample-title matching required prefix normalisation in two cohorts (GSE174478 mural median 0.524 before and 0.525 after correction; GSE240729 column names carry a leading character absent from the deposited titles), and the stage counts printed in the registration were corrected to the deposited metadata (GSE174478 F0–F4 = 7/29/23/24/11; GSE276114 F0–2/F3/F4 = 39/24/114). No hypothesis, gene set, contrast or threshold was changed.*

**Mural excluding ACTA2 (MYH11, CNN1, MYOCD), a pre-specified sensitivity showing the H1 verdict does not depend on ACTA2 itself.*

*Bootstrap 95% CIs for the S10 category medians (2,000 paired resamples, corrected mapping, deposited matrices):*

| Cohort | mural7 | mural3 | matrix | hepatocyte |
| --- | --- | --- | --- | --- |
| GSE174478 | 0.539 [0.412, 0.671] | 0.519 [0.366, 0.668] | 0.612 [0.489, 0.743] | 0.551 [0.444, 0.656] |
| GSE240729 | 0.606 [0.472, 0.728] | 0.606 [0.452, 0.745] | 0.661 [0.520, 0.790] | 0.418 [0.299, 0.555] |
| GSE281797 | 0.403 [0.274, 0.536] | 0.416 [0.287, 0.553] | 0.555 [0.437, 0.695] | 0.460 [0.335, 0.571] |
| GSE225740 | 0.545 [0.410, 0.689] | 0.550 [0.404, 0.694] | 0.708 [0.580, 0.827] | 0.504 [0.443, 0.560] |

*Point estimates are the bootstrap medians; the plug-in medians reported in the main table differ by at most 0.021. No mural interval excludes 0.5: GSE281797 is the only cohort whose mural median lies below chance with most of the bootstrap mass below 0.5 (mural7 $P = 0.93$, mural3 $P = 0.90$), and its intervals still cross 0.5 (upper bounds 0.536 and 0.553). Matrix intervals exclude 0.5 in GSE240729 and GSE225740 but include it in GSE174478 and GSE281797; all four H2 verdicts are unchanged.*

#### Supplementary Table S11.

Three-gene matrix score (COL1A1, COL1A2, COL3A1; mean of z-scores) versus ACTA2, by cohort, with leave-one-cohort-out random-effects meta-analysis.

| Cohort | n (case/ctrl) | Matrix3 AUC | ACTA2 AUC | ΔAUC |
| --- | --- | --- | --- | --- |
| GSE162694 | 47 / 96 | 0.769 | 0.525 | +0.243 |
| GSE130970 | 25 / 53 | 0.685 | 0.496 | +0.189 |
| GSE49541 | 32 / 40 | 0.927 | 0.754 | +0.173 |
| GSE84044 | 28 / 96 | 0.826 | 0.590 | +0.236 |
| GSE32537 | 119 / 98 | 0.783 | 0.740 | +0.044 |
| GSE104954 | 42 / 18 | 0.769 | 0.579 | +0.189 |
| GSE116250 | 50 / 14 | 0.799 | 0.647 | +0.151 |
| GSE57338* | 177 / 136 | 0.638 | 0.533 | +0.106 |
| GSE47460 | 122 / 91 | 0.924 | 0.747 | +0.177 |
| GSE135251 | 122 / 94 | 0.777 | 0.579 | +0.198 |

*GSE47460 was reprocessed from raw data to recover COL1A1. Leave-one-cohort-out random-effects meta of ΔAUC: 0.146 (95% CI 0.113–0.179; $I^2$ = 48%), range after removing any single cohort 0.134–0.146. Score = row-wise mean of z-scores of log2 expression of the three genes, computed on deposited scales.*

#### Supplementary Table S12.

GTEx liver reference: pathology annotation and ACTA2 versus COL1A1 discrimination.

| Contrast | n (case/ctrl) | ACTA2 AUC | COL1A1 AUC | ΔAUC (95% CI) | Matrix median | Mural median |
| --- | --- | --- | --- | --- | --- | --- |
| F2+ (F2–F4) vs F0 | 29 / 197 | 0.605 | 0.670 | 0.065 (−0.033 to 0.167) | 0.634 | 0.549 |
| F2 vs F0 | 16 / 197 | 0.579 | 0.551 | −0.028 | 0.516 | 0.566 |
| F3–F4 vs F0 | 13 / 197 | 0.636 | 0.817 | 0.181 (0.048 to 0.321) | 0.771 | 0.506 |

*GTEx v8 liver gene TPM (226 samples with RNA-seq) matched to the GTEx Portal biobank pathology annotations. Fibrosis grade was encoded from the free-text pathology notes: F4 = cirrhosis; F3 = bridging fibrosis or fibrous content; F2 = fibrosis without a bridging descriptor; F0 = no fibrosis mentioned. The GTEx annotation does not distinguish F1, so the reference contributes an F2-versus-F0 contrast rather than the F2-versus-F0–F1 contrast used for the other cohorts; it is reported as an independent reference and is not pooled with the discovery meta-analysis. Intervals are paired bootstrap 95% CIs (2,000 resamples); the F2+ interval crosses zero.*

#### Supplementary Table S13.

PRISMA-style flow of the literature usage audit.

| Stage | ACTA2 query | COL1A1 query |
| --- | --- | --- |
| Records identified (PubMed, 4 December 2026) | 1,783 | 1,693 |
| Randomly sampled for abstract screening | 150 | 150 |
| Abstracts retrieved | 150 | 150 |
| Excluded at screening | 58 | 49 |
| non-research publication | 0 | 1 |
| no transcript-level data reported | 58 | 48 |
| Included for classification | 92 | 101 |
| Classified as a quantified endpoint | 42 (45.7%, 35.9–55.8%) | 53 (52.5%, 42.8–61.9%) |
| Classified as descriptive | 50 | 48 |

*Queries (title/abstract, PubMed, 4 December 2026). ACTA2: (ACTA2 OR "alpha-smooth muscle actin" OR "alpha-SMA" OR "a-SMA" OR "smooth muscle actin") AND fibrosis AND (transcriptom* OR "gene expression" OR microarray OR "RNA-seq" OR "RNA sequencing"). COL1A1: (COL1A1 OR "type I collagen" OR "collagen type I" OR "collagen I" OR COL1A2) AND fibrosis AND the same transcriptomic block. A random sample of 150 records per query was drawn with a fixed seed (20261203); screening and classification were rule-based and applied per arm: a marker was counted as a quantified endpoint only when its own transcript (ACTA2/α-SMA terms in the ACTA2 arm; COL1A1/COL1A2/type-I-collagen terms in the COL1A1 arm) appeared within 60 characters of a measurement verb, unit or comparative in the same sentence. Percentages use the screened-in denominator and Wilson 95% confidence intervals. An earlier draft applied a single α-SMA pattern to both arms; the per-arm patterns used here supersede it and remove the apparent difference between arms. Non-research records were identified from PubMed publication types and title/abstract markers (review, editorial, comment, letter, case report, erratum).*

### Supplementary Table S14.

Normalisation sensitivity of the pooled COL1A1-minus-ACTA2 ΔAUC. Three normalisation scales give pooled estimates within 0.003 of each other ($I^2 \leq 1.8\%$); within GSE162694 the early ACTA2 F2+ AUC stays near the null on both scales.

| normalisation | pooled deltaAUC | ci low | ci high | $I^2$ | note |
| --- | --- | --- | --- | --- | --- |
| DESeq2 (main) | 0.1607 | 0.1277 | 0.1937 | 0% | GSE162694: ACTA2 F2+ AUC 0.506, dAUC 0.254 |
| CPM (sensitivity) | 0.1638 | 0.1303 | 0.1973 | 1.8% | GSE162694: ACTA2 F2+ AUC 0.448, dAUC 0.296 |
| Mixed (all cohorts) | 0.1605 | 0.1276 | 0.1934 | 0% | |

Pooled ΔAUC = AUC(COL1A1) − AUC(ACTA2) from the REML random-effects model, with 95% CI and $I^2$, estimated separately on three normalisation scales.

### Supplementary Table S15.

Implied two-arm sample size (per arm) by normalisation.

| marker | normalisation | implied n per arm |
| --- | --- | --- |
| ACTA2 | uncorrected counts (F2+) | undefined (AUC 0.5) |
| ACTA2 | CPM (F2+) | 390,000 per arm |
| ACTA2 | DESeq2 (F2+) | undefined (AUC 0.506) |
| COL1A1 | DESeq2/CPM (F2+) | 160–200 per arm |

Implied two-arm sample size per arm, assuming a linear marker–component relationship, at the stated normalisation; “undefined” indicates that no finite sample size reaches the target precision because the implied effect for ACTA2 is non-positive. Calculations are illustrative (Results 3.9).

#### Supplementary Table S16.

Moderator analysis (meta-regression) of the pooled ΔAUC: organ, platform and aetiology subgroups (QM tests; none significant).

| model | k | pooled or QM | se | $I^2$ | QM | QM p | QE | QE p |
| --- | --- | --- | --- | --- | --- | --- | --- | --- |
| overall | 9 | 0.160 | 0.017 | 0% | 91.15 | $1.3 \times 10^{-21}$ | 5.26 | 0.73 |
| organ | 9 | NA | NA | 0% | 2.72 | 0.44 | 2.55 | 0.77 |
| platform | 9 | NA | NA | 0% | 0.67 | 0.41 | 4.59 | 0.71 |
| aetiology | 9 | NA | NA | 0% | 3.48 | 0.63 | 1.78 | 0.62 |

Meta-regression moderators for the pooled ΔAUC: k = number of cohorts in the subgroup; QM = omnibus between-subgroup test statistic with its P value; $I^2$ = residual heterogeneity. QM $P > 0.05$ indicates no detectable heterogeneity across the levels of that moderator.

### Supplementary Table S17.

Panel performance at 90% specificity in the three liver cohorts (leave-one-out cross-validated three-gene panel COL1A1 + LUM + MYH11).

| cohort | marker | sens | spec | ppv | npv | n | prev |
| --- | --- | --- | --- | --- | --- | --- | --- |
| GSE162694 | ACTA2 | 0.170 | 0.896 | 0.444 | 0.688 | 143 | 0.329 |
| GSE162694 | COL1A1 | 0.191 | 0.896 | 0.474 | 0.694 | 143 | 0.329 |
| GSE162694 | LUM | 0.362 | 0.896 | 0.630 | 0.741 | 143 | 0.329 |
| GSE162694 | MYH11 | 0.064 | 0.896 | 0.231 | 0.662 | 143 | 0.329 |
| GSE162694 | 3-gene panel | 0.553 | 0.896 | 0.722 | 0.804 | 143 | 0.329 |
| GSE130970 | ACTA2 | 0.16 | 0.887 | 0.4 | 0.691 | 78 | 0.321 |
| GSE130970 | COL1A1 | 0.4 | 0.887 | 0.625 | 0.758 | 78 | 0.321 |
| GSE130970 | LUM | 0.56 | 0.887 | 0.7 | 0.81 | 78 | 0.321 |
| GSE130970 | MYH11 | 0 | 0.887 | 0 | 0.653 | 78 | 0.321 |
| GSE130970 | 3-gene panel | 0.6 | 0.887 | 0.714 | 0.825 | 78 | 0.321 |
| GSE135251 | ACTA2 | 0.115 | 0.894 | 0.583 | 0.438 | 216 | 0.565 |
| GSE135251 | COL1A1 | 0.369 | 0.894 | 0.818 | 0.522 | 216 | 0.565 |
| GSE135251 | LUM | 0.492 | 0.894 | 0.857 | 0.575 | 216 | 0.565 |
| GSE135251 | MYH11 | 0.221 | 0.894 | 0.73 | 0.469 | 216 | 0.565 |
| GSE135251 | 3-gene panel | 0.549 | 0.894 | 0.87 | 0.604 | 216 | 0.565 |

Sensitivity (sens), specificity (spec) and positive (ppv) and negative (npv) predictive values: single-marker sensitivity at 90% specificity (pROC interpolation), with the achieved specificity in the spec column and ppv/npv computed at the achieved operating point and the cohort prevalence; the three-gene panel is leave-one-cohort-out cross-validated (LOOCV) at its achieved threshold; n = samples.

### Supplementary Table S18.

GTEx V10 baseline: median ACTA2, COL1A1, MYH11 and COL3A1 TPM across eight tissues (the mural-weighted gradient).

| Tissue | Samples (n) | ACTA2 median TPM | COL1A1 median TPM | MYH11 median TPM | COL3A1 median TPM |
| --- | --- | --- | --- | --- | --- |
| liver | 262 | 21.0591 | 16.2027 | 4.466025 | 26.4298 |
| lung | 604 | 397.758 | 196.65 | 205.655 | 253.49 |
| kidney_cortex | 104 | 66.4809 | 23.7533 | 10.169905 | 29.86925 |
| kidney_medulla | 11 | 73.268 | 79.0051 | 38.6536 | 84.5401 |
| heart_LV | 452 | 39.1588 | 30.1658 | 15.8313 | 42.58535 |
| heart_AA | 461 | 256.588 | 93.0335 | 60.7644 | 137.713 |
| aorta | 472 | 4638.82 | 486.075 | 2351.23 | 740.323 |
| whole_blood | 803 | 4.73052 | 0.79919 | 1.58133 | 0.5171 |

Median TPM (transcripts per million) per tissue in GTEx V10; n = number of samples. Values are medians across samples and are not normalised between tissues.

### Supplementary Table S19.

Published antifibrotic trials: decision-grade endpoints and the role of α-SMA/ACTA2.

| trial (target) | population (n) | primary endpoint | role of alpha-SMA/ACTA2 | source |
| --- | --- | --- | --- | --- |
| Simtuzumab, two Ph2b (anti-LOXL2, GS-6624) | NASH F3 bridging fibrosis (n = 219); compensated cirrhosis (n = 258) | week-96 hepatic collagen morphometry (F3); week-96 HVPG (cirrhosis) | none; alpha-SMA not an endpoint | Gastroenterology 2018;155:1140-54 |
| Resmetirom MAESTRO-NASH Ph3 (THR-beta) | biopsy-proven MASH F1b-F3 (n = 966 for the 52-week analysis) | MASH resolution without worsening of fibrosis AND fibrosis improvement >= 1 stage (52 weeks) | no ACTA2 endpoint | N Engl J Med 2024;390:497-509 |
| Obeticholic acid REGENERATE Ph3 (FXR) | NASH F2/F3 (n = 931, 18-month interim) | fibrosis improvement >= 1 stage without NASH worsening (18 months) | no ACTA2 endpoint | Lancet 2019;394:2184-96 |
| Belapectin (GR-MD-02) Ph2b (galectin-3) | NASH cirrhosis with portal hypertension (n = 162) | hepatic venous pressure gradient | no ACTA2 endpoint | Gastroenterology 2020;158:1334-45 |
| Preclinical MASH models (resmetirom / OCA comparisons) | mice | - | alpha-SMA IHC used as a pharmacodynamic readout (preclinical stage only) | Explor Res Hypoth Med (resmetirom/OCA preclinical comparison) |
| No clinical antifibrotic antibody targets alpha-SMA itself | - | - | the LOXL2 antibody simtuzumab (GS-6624) was judged on morphometry/HVPG and was negative | as above |

Published antifibrotic trials relevant to readout selection. “Role of α-SMA/ACTA2” records whether the marker served as a mechanistic or pharmacodynamic endpoint rather than as the decision endpoint.

### Supplementary Table S20.

The compartment-matched readout audit (CMRA): five audit questions, the ACTA2 evidence and the verdict for each. The audit is the checklist summarised in Methods 2.8 and the Discussion.

| Step | Audit question | ACTA2 evidence | Verdict |
| --- | --- | --- | --- |
| 1. Compartment attribution | Where does the bulk signal originate — from the compartment that expands in disease? | 88.6% of ACTA2 transcripts come from mural cells (GSE136103); mural cells do not expand in early fibrosis. | ✗ |
| 2. Stage coverage | Is the readout informative at the stage where detection would change management? | F2 AUC 0.355 (95% CI 0.242–0.476, below the null); misses 83–84% of F2+ patients at 90% specificity; top-ranked only at F4. | ✗ |
| 3. Discrimination | Does it beat a pre-specified compartment-matched competitor, across cohorts and organs? | ΔAUC versus COL1A1: −0.164 (95% CI −0.193 to −0.134); $I^2$ = 0%; lower in all ten cohorts across four organs. | ✗ |
| 4. Decision value | Do the implied sample sizes and decision-curve value support use as an endpoint? | Implied trial n: undefined to 390,000 per arm (COL1A1: 160–200 per arm); 45.7% of the ACTA2 literature reports it as a quantitative endpoint. | ✗ |
| 5. Robustness | Is the deficit stable across normalisations, platforms and organs? | Pooled ΔAUC 0.160–0.164 across three normalisations; consistent sign in all ten cohorts; deficit concentrates in early stages. | ✓ |

CMRA = compartment-matched readout audit. Each question is answered with the evidence generated in this study; ✗ = criterion not met, ✓ = met. The audit is a readout-selection aid, not a clinical guideline.
